# Unsupervised machine learning identifies prognostic phenotypes of systemic sclerosis-associated pulmonary hypertension: derivation and external validation

**DOI:** 10.64898/2026.12.01.26369436

**Authors:** Matthew R. Lammi, Sarah Khan, Rupali Sood, Amita Krishnan, Rahul Argula, Ami Shah, Laura Hummers, Monica Mukherjee, Sonye Danoff, Paul Hassoun, Virginia Steen, Stephen C. Mathai

## Abstract

**Rationale:** Pulmonary hypertension (PH) is a heterogeneous condition in patients with systemic sclerosis (SSc), making it challenging to categorize within the traditional classification paradigm. This may cause disparate treatments and outcomes across the spectrum of precapillary SSc-PH.

**Objectives:** Compare the prognostic accuracy of traditional PH classification with an unsupervised machine learning approach incorporating demographics, SSc disease characteristics, functional status, and hemodynamics.

**Methods:** We included two independent precapillary SSc-PH cohorts: a multicenter derivation cohort (n=285) and a single-center validation cohort (n=179). K-means clustering iteratively derived clusters using (1) baseline demographic, clinical, and hemodynamic variables; (2) baseline variables + diffusion capacity (DLCO); (3) baseline variables + DLCO + forced vital capacity (FVC) + radiographic fibrosis. Model performance for survival and hospitalization was compared by using C-indices and Akaike information criteria. We validated the optimal clustering approach by using Gower’s method to assign individual patients to clusters.

**Measurements and Main Results:** In the derivation cohort, each cluster-based approach outperformed traditional PH classification in discrimination (C-index 0.67-0.71 vs 0.57) and model fit. The optimal four-cluster system was characterized by digital ulcers, age, SSc disease characteristics, and hemodynamics. In the validation cohort, the four-cluster model retained superior discrimination (C-index 0.65 vs 0.61), with the lowest- and highest-risk clusters retaining their prognostic positions. Addition of FVC and radiographic fibrosis extent worsened model fit/parsimony without improving discrimination.

**Conclusions:** Machine learning–derived clustering identified four prognostically distinct SSc-PH phenotypes that outperformed traditional classification. This framework may enable more precise prognostication and warrants evaluation as a risk-adapted treatment strategy.

**Impact:** The traditional pulmonary hypertension (PH) classification paradigm for patients with systemic sclerosis (SSc) relies on arbitrary interstitial lung disease (ILD) severity cut-offs that fail to capture the clinical heterogeneity within SSc-PH. This study demonstrates that a multilayered, data-driven approach which integrates demographics, disease characteristics, and hemodynamics more accurately stratifies SSc-PH risk than does ILD-based classification. By unpacking the underlying heterogeneity of SSc-PH phenotypes, this framework may enable more precise prognostication and inform a risk-adapted treatment strategy.

**At a Glance Commentary:** In patients with systemic sclerosis (SSc), pulmonary hypertension (PH) is difficult to categorize with the traditional PH classification paradigm because overlapping features of pulmonary arterial hypertension and interstitial lung disease (ILD) make decisions about treatment intensity challenging. In this study, an unsupervised machine learning clustering approach more accurately predicted survival and hospitalization than the traditional group 1 and group 3 SSc-PH classification scheme. Cluster membership was driven by features such as digital ulcer history, hemodynamics, age, and SSc duration and subtype. The highest- and lowest-risk clusters were reproduced in an independent validation cohort. Importantly, adding ILD metrics (forced vital capacity and radiographic ILD extent) degraded model fit/parsimony without improving discrimination. Therefore, the traditional PH classification paradigm for SSc-PH, which relies on presence and severity of ILD, should be reconsidered so that clinicians can more accurately phenotype and prognosticate across the SSc-PH spectrum.

## Introduction

Pulmonary hypertension (PH), defined as a mean pulmonary artery pressure (mPAP) >20 mmHg on right heart catheterization (RHC), is a leading cause of death in patients with systemic sclerosis (SSc). Up to one-third of SSc patients with high-risk features have PH^1^ owing to pulmonary vasculopathy (group 1 PH, pulmonary arterial hypertension [PAH]), left-heart disease (group 2), or interstitial lung disease (ILD; group 3). Data have shown that ∼25% of SSc patients with ILD have precapillary PH,^2^ which is associated with reduced survival.^3^ However, differentiating between patients with group 1 and group 3 SSc-PH is challenging because their RHC values may be indistinguishable, ILD is present in up to 60% of SSc patients,^4,5^ and ILD extent does not correlate with PH severity.^6^

Patients with SSc-ILD-PH have a higher mortality rate than those with SSc-PAH^7–9^, which has not improved over time like their SSc-PAH counterparts^10^. While this mortality gap is likely driven by the overlapping diseases in SSc-ILD-PH, it may be in part due to undertreatment in some patients with group 3 PH^11^. One study suggested that when patients with SSc-ILD-PH were treated more aggressively, they experienced similar improvement in hemodynamics and 6-minute walk distance (6MWD).^9^ Yet, how to properly select SSc-ILD-PH patients for aggressive combination therapy is unknown. The guidelines have acknowledged a continuum between group 1 and group 3 PH,^12–14^ but research is needed to define novel ways to classify and treat these patients. One promising approach is to use unsupervised machine learning (ML) to identify previously unrecognized phenotypes. One prior study used ML to group patients with SSc-PH into four clusters, but their clustering approach resulted in a recapitulation of the traditional group 1 and 3 classifications.^8^

The aim of this study was to use unsupervised ML to cluster patients, independent of ILD presence or severity, from the prospectively collected, multicenter PHAROS registry with subsequent validation in a Johns Hopkins University (JHU) SSc-PH database. We hypothesized that a cluster-based approach would identify novel phenotypes that more accurately prognosticate outcomes than the traditional group 1 and 3 designations.

## Methods

### Study design and participants

This was a retrospective analysis of two observational cohorts. Clusters were derived from the multicenter PHAROS (Pulmonary Hypertension Assessment and Recognition in Scleroderma, ClinicalTrials.gov NCT00377949) registry, with data collected prospectively from May 2005 to March 2016. Participants were included in this analysis if they were diagnosed within 6 months of registry enrollment with precapillary PH, defined on RHC as an mPAP >20 mmHg with a pulmonary artery wedge pressure (PAWP) ≤15 mmHg and pulmonary vascular resistance (PVR) >2 Wood units.^13^ Participants with missing forced vital capacity (FVC) or computed tomography (CT) scan results were excluded from analysis (Supplemental Figure 1). The second cohort included SSc patients enrolled from 2003 to 2024 into the JHU registry who fulfilled the hemodynamic criteria for precapillary PH and had available FVC and CT scan data. No sample size calculation was performed because this was a sample of all participants who met the selection criteria.

### Variables and definitions

We collected information on demographics, SSc subtype^15^ (limited, diffuse, or unclassified), autoantibody profile, SSc duration (years from first occurrence of a non-Raynaud’s symptom), history of digital ulcers (DUs), percent predicted FVC and diffusion capacity of lungs for carbon monoxide [DLCO]), 6MWD, oxygen use, RHC hemodynamics, and functional class. Since some patients had B-type natriuretic peptide (BNP) and others had NT-proBNP, natriuretic peptide levels were characterized as low, intermediate, or high based on thresholds used in the REVEAL Lite 2 risk calculator^16^. Thoracic high-resolution CT (HRCT) scans were characterized by extent of pulmonary fibrosis, which was scored as none, mild, moderate, or severe at the participating PHAROS sites and as limited, indeterminate, or extensive at JHU using the approach of Goh et al.^17^ Initial PH therapy was defined as being prescribed within 3 months of PH diagnosis and was categorized as monotherapy, dual therapy, or combination therapy that included a prostacyclin agonist.

For the traditional classification scheme, we used definitions from prior PHAROS studies:^6^ group 1 PH (PAH) was defined as a precapillary hemodynamic profile with an FVC ≥65% predicted and mild or no fibrosis on HRCT scan. Group 3 PH (ILD-associated) was defined as a precapillary hemodynamic profile with an FVC <65% predicted and/or moderate-severe fibrosis on HRCT.

### K-means clustering

We selected K-means clustering for SSc-PH phenotyping because it produces clinically interpretable clusters optimized for within-cluster homogeneity. K-nearest neighbors method was used to impute missing values and create a complete dataset, with missingness assumed missing-at-random. Clustering variables included demographics (age, sex), SSc disease characteristics (SSc duration, cutaneous subtype, antibody profile, DUs), functional class, hemodynamics (mPAP, PAWP, PVR), and echocardiographic parameters (pericardial effusion, left ventricular ejection fraction, estimated right ventricular systolic pressure [RVSP]). Natriuretic peptides were not included as clustering variables since this was a mix of BNP and proBNP values.

The initial optimal number of clusters (*k*) was determined with the elbow method,^18^ which identifies the inflection point at which adding more clusters no longer reduces within-cluster variance. To assess initialization sensitivity, we performed K-means 20 times with different random seeds. An iterative approach evaluated whether progressive addition of functional and imaging variables improved phenotypic discrimination. Clusters were derived with (1) baseline demographic, clinical, and hemodynamic variables; (2) baseline variables + DLCO; (3) baseline variables + DLCO + FVC and HRCT-derived fibrosis extent. We calculated relative variable importance (F-statistics) for each iteration to identify the most discriminatory variables for each phenotype and created Sankey plots to visualize individual patient movement between clusters when the iterations were applied.

Derivation-derived clusters were validated in an independent cohort of 179 JHU SSc-PH patients. To assign validation patients to clusters accommodating missing data and mixed variable types, we used weighted Gower’s distance,^19^ a metric appropriate for heterogeneous data without arbitrary binary recoding. Variable weights were derived from F-statistics from derivation clustering, with higher values indicating greater cluster discrimination. Each validation patient was assigned to the derivation cluster with minimum Gower distance. As there is no validated criterion for cluster replication, we assessed validation success by comparing cluster-specific means between cohorts, pre-specifying that a <20% relative difference indicates well-preserved clusters.

### Statistical methods

Baseline characteristics at the time of RHC were compared between group 1 and group 3 PH with a t-test, Mann-Whitney U, or Fisher’s test and between clusters with one-way ANOVA, Kruskal-Wallis, or Fisher’s test. In the derivation cohort, five patients lacked follow-up and were excluded from outcome analysis. Kaplan-Meier analysis was used to assess all-cause mortality and hospitalization-free survival (PHAROS derivation cohort) and lung transplant-free survival and survival free from transplant or hospitalization (JHU validation cohort). Hospitalizations were related to a cardiopulmonary cause with etiology determined by the site investigator; transplant data were not available in PHAROS. Multivariable adjustments were made for the group 1 versus group 3 PH survival analysis (age, sex, PH-specific therapy) and for the cluster comparison (FVC, PH-specific therapy). Because cluster membership is a composite phenotype, outcome models were not adjusted for the individual cluster-defining variables. We calculated Harrell’s concordance index (C-index) for each classification approach to quantify model discrimination and used the Newson method to compare C-indices. We also calculated Akaike information criteria (AIC) to assess the balance of parsimony and model fit. AIC values were calculated from Cox proportional hazards models fit in the same analytic cohort, with each classification approach entered as a categorical predictor. A lower AIC represents better data fit. We used the Burnham and Anderson^20^ heuristic in which an AIC difference of 4-7 indicates considerable support and >10 demonstrates strong support for the lower AIC model.

Calibration of the cluster model was assessed at 3 years by calculating predicted risk from Cox models and plotting against observed risk in the JHU cohort. Since there was a higher event rate in the validation cohort, models were recalibrated by re-estimating baseline survival with the linear predictor held fixed. Calibration-in-the-large was summarized as the ratio of observed to mean predicted 3-year risk (O/E). The calibration slope was the coefficient of the PHAROS linear predictor in a Cox model fit in JHU, with 1 indicating perfect agreement of relative hazards and values below 1 indicating overestimated relative hazards

Additional details on the Gower’s distance methodology, centroid definitions, missing data handling, calibration methodology, and sensitivity analyses are provided in Supplemental Methods.

Statistical analyses were conducted in STATA (v. 18) and R Studio (v. 2026.04.0). GraphPad Prism (v. 10.1.1) was used for data visualization. Claude (Haiku 4.5) was used for assistance in statistical code generation and interpretation. After using this tool, the corresponding author reviewed and edited the content as needed and takes full responsibility for the content of the published article. Institutional review board approval was attained for this analysis (JHU IRB #00423521).

## Results

### PHAROS cohort: traditional classification system for SSc-PH

When classified by traditional definitions based on FVC and ILD extent, patients with group 3 PH (n=114) were more likely than those with group 1 PH (n=171) to be male and younger with a diffuse cutaneous subtype and anti-Scl70 antibody (Table 1). Group 3 patients had a lower average DLCO (32 ± 14 vs 45 ± 16 mL/min/mmHg) than group 1 patients and more required oxygen (59% vs 41%). Group 3 PH was characterized by a lower median mPAP (30 [interquartile range 25, 37] vs 33 [28, 43] mmHg) and PVR (3.8 [2.7, 5.8] vs 5.1 [3.9, 6.2] Wood units), a similar 6MWD, but worse functional class compared with group 1 PH. Initial PH therapy was similar between groups, although subjects with group 3 PH tended to have a higher rate of monotherapy (49%) than those with group 1 PH (37%).

**Table 1.** Baseline characteristics and outcomes for patients with group 1 or group 3 pulmonary hypertension from the PHAROS derivation cohort.

| **Variable** | **Group 1 PH** | **Group 3 PH** | ***p* value** |
|---|---|---|---|
|  | n=171 | n=114 |  |
| Age, years | 60 ± 10 | 55 ± 11 | 0.0003 |
| Sex, female | 89% | 74% | 0.002 |
| Race |  |  | 0.27 |
| Non-Hispanic White | 78% | 68% |  |
| Non-Hispanic Black | 12% | 21% |  |
| SSc subtype |  |  | <0.0001 |
| Limited | 72% | 50% |  |
| Diffuse | 25% | 42% |  |
| Unclassified | 4% | 9% |  |
| Autoantibody |  |  |  |
| ACA | 40% | 11% | <0.0001 |
| Anti-Scl70 | 3% | 26% | <0.0001 |
| Isolated nucleolar | 26% | 16% | 0.06 |
| SSc duration, years | 8 (3, 16) | 7 (4, 12) | 0.21 |
| Digital ulcers | 12% | 14% | 0.58 |
| ppFVC | 86 ± 14 | 59 ± 15 | N/A |
| ppDLCO | 45 ± 16 | 32 ± 14 | <0.0001 |
| FVC/DLCO ratio | 2.1 ± 0.9 | 2.2 ± 1.0 | 0.79 |
| 6MWD, m | 349 ± 141 | 349 ± 136 | 0.99 |
| Oxygen need | 41% | 59% | 0.02 |
| CT fibrosis extent |  |  | N/A |
| None | 62% | 9% |  |
| Mild | 38% | 13% |  |
| Moderate | 0% | 58% |  |
| Severe | 0% | 20% |  |
| Echo estimated RVSP, mmHg, | 53 (40, 71) | 49 (40, 60) | 0.12 |
| Echo LVEF, % | 60 (55, 65) | 60 (57, 65) | 0.90 |
| Echo pericardial effusion | 34% | 25% | 0.10 |
| mPAP, mmHg | 33 (28, 43) | 30 (25, 37) | 0.001 |
| PAWP, mmHg | 10 ± 3 | 10 ± 3 | 0.79 |
| CO, L/min | 5.1 (3.9, 6.2) | 5.1 (4.4, 6.0) | 0.68 |
| PVR, Wood units | 4.7 (3.0, 8.2) | 3.8 (2.7, 5.8) | 0.03 |
| NT-proBNP or BNP category |  |  | 0.006 |
| Low | 28% | 53% |  |
| Intermediate | 49% | 33% |  |
| High | 23% | 14% |  |
| Functional class |  |  | 0.02 |
| One | 19% | 9% |  |
| Two | 43% | 38% |  |
| Three | 34% | 45% |  |
| Four | 4% | 9% |  |
| Initial PH therapy |  |  | 0.10 |
| None | 20% | 21% |  |
| Monotherapy | 37% | 49% |  |
| Dual therapy | 29% | 23% |  |
| Combination with prostanoid | 14% | 7% |  |
| Median survival, years | Not achieved | 5.1 | 0.009 |
| Median hospital-free survival, years | 4.2 | 3.8 | 0.15 |

Abbreviations: 6MWD, 6-minute walk distance; ACA, anti-centromere; BNP, B-type natriuretic peptide; CO, cardiac output; CT, computed tomography; Echo, echocardiogram; LVEF, left ventricular ejection fraction; mPAP, mean pulmonary artery pressure; PAWP, pulmonary artery wedge pressure; PH, pulmonary hypertension; ppDLCO, percent predicted diffusion capacity of lungs for carbon monoxide; ppFVC, percent predicted forced vital capacity; PVR, pulmonary vascular resistance; RVSP, right ventricular systolic pressure; SD, standard deviation; SSc, systemic sclerosis.
Data are shown as mean ± standard deviation, median (interquartile range), or percentages

Over a cumulative risk period of 1089 person-years, 115 patients died. Mortality was 63% greater among patients with group 3 PH than among those with group 1 PH (hazard ratio [HR] for death of 1.63 [95% CI, 1.13-2.35], *p*=0.009, Figure 1A). This difference persisted after multivariable adjustment for age, sex, and PH-specific therapy (HR 1.76 [95% CI, 1.19-2.60], *p*=0.005). Hospitalization-free survival did not differ significantly between groups 1 and 3 PH (HR 1.12 [95% CI, 0.96-1.32], *p*=0.15, Figure 1B).

**Figure 1.**
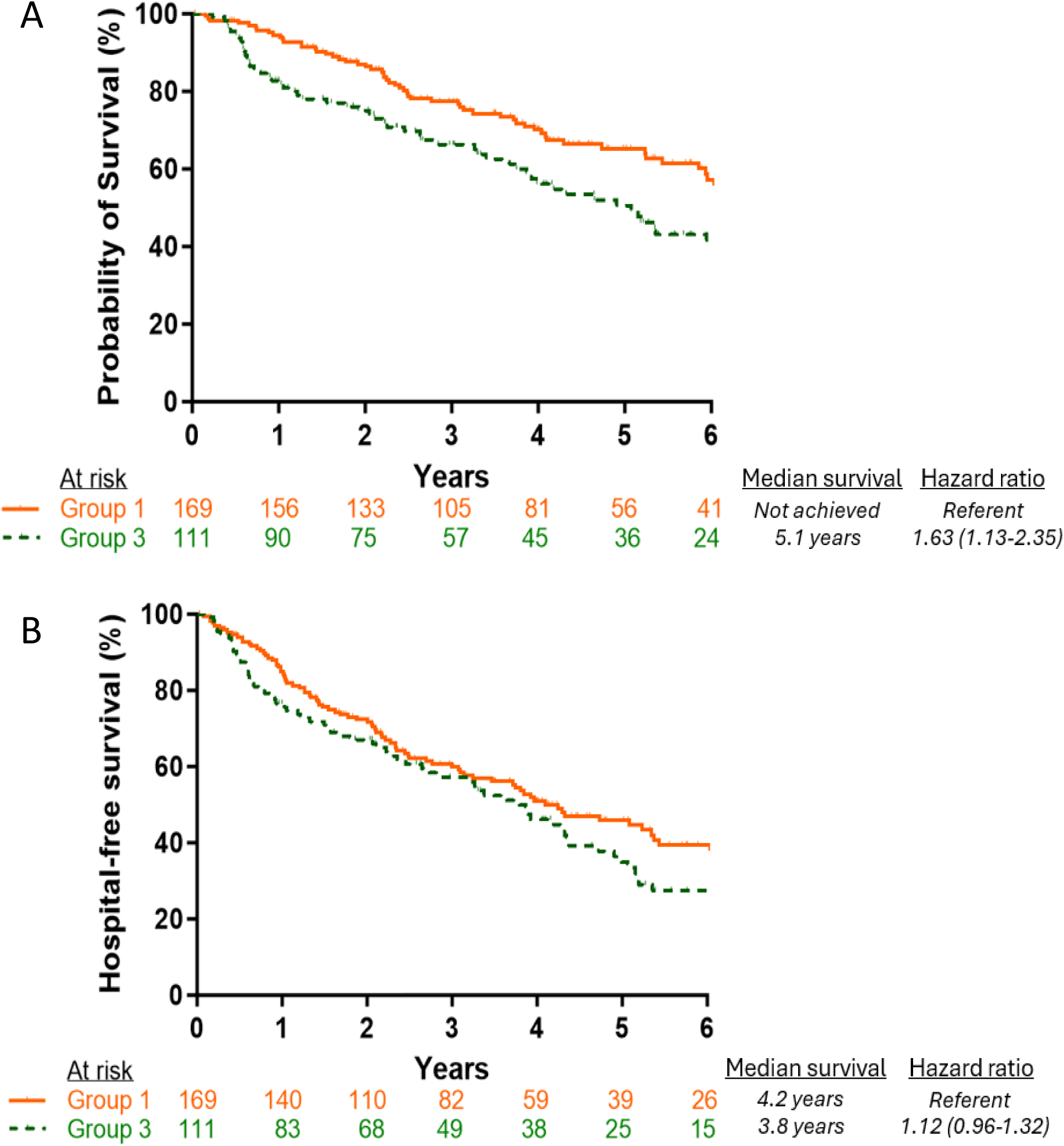
Overall survival (A) and hospitalization-free survival (B) for patients with traditionally defined group 1 and group 3 pulmonary hypertension from the PHAROS derivation cohort.

### PHAROS cohort: cluster derivation and outcome assessment

#### Five clusters

The elbow method determined that the optimal number of clusters was five (Supplemental Figure 2). K-means clustering identified five distinct clusters (Supplemental Figure 3). Cluster 4 (C4) contained the highest proportion of group 1 patients (77%), and C3 had the highest proportion of group 3 patients (66%, Supplemental Figure 4). Clusters differed primarily based on DUs, cutaneous SSc subtype, SSc disease duration, PH severity, and FVC (Supplemental Table 1). Survival was highest for C1, followed by C2 and C3, which were similar. C5 had the worst survival (Supplemental Figure 5A). Hospitalization-free survival followed a similar pattern (Supplemental Figure 5B). Results were unchanged when adjusted for FVC and initial PH-specific therapy intensity (*p*<0.0001 for survival and hospitalization-free survival).

#### Four clusters

Because survival and hospitalization overlapped for clusters 2 and 3, we explored a 4-cluster model (Supplemental Figure 6A). DUs, PVR and mPAP, echo estimates of RVSP, and SSc subtype represented the variables of highest relative importance (Supplemental Figure 6B). A Sankey plot (Figure 2A) confirmed that most patients who were in C2 and C3 with the 5-cluster strategy aggregated into one cluster (new C2). C4 contained the highest proportion of traditional group 1 PH patients, and themes emerged for patient characteristics between clusters (Figure 3A). PVR was similar for C1 and C2 but was sequentially higher in C3 and C4 (Table 2). FVC was lowest and CT fibrosis extent was greatest for C2. Interestingly, patients with DUs were exclusively in C3.

**Figure 2.**
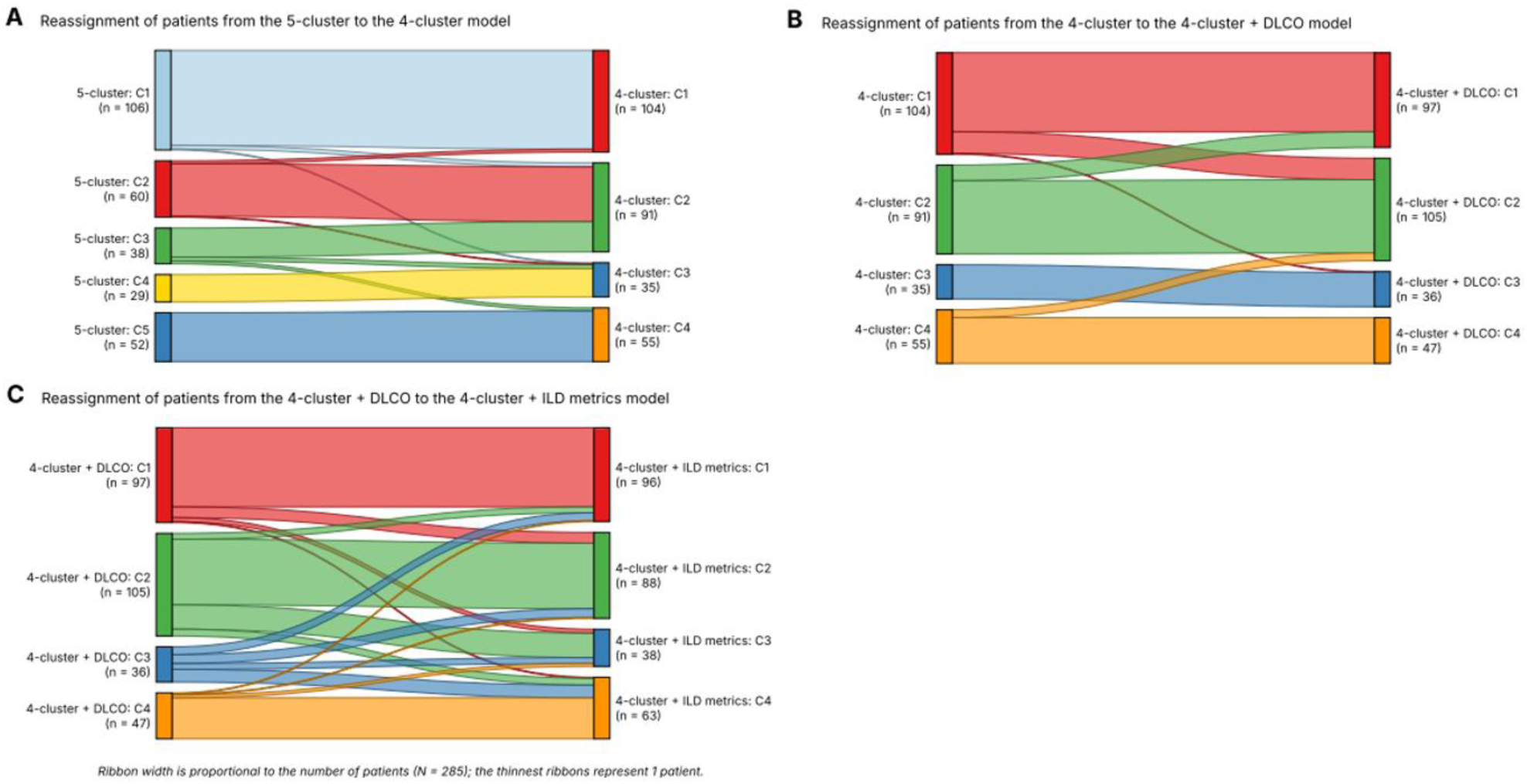
Sankey plots showing movement of individual patients according to the clustering iterations in the PHAROS derivation cohort. (A) Movement from the 5-cluster to the 4-cluster approach, showing that the majority of patients from clusters 2 and 3 (from the 5-cluster iteration) collapsed into a single cluster (cluster 2 from the 4-cluster iteration). (B) Movement from the 4-cluster to the 4-cluster + DLCO approach, demonstrating that a significant proportion of patients from clusters 1 and 2 (from the 4-cluster iteration) changed clusters when DLCO was added as a variable. (C) Movement from the 4-cluster + DLCO to the 4-cluster + ILD metric approach, revealing that there was substantial re-ordering when ILD metrics were incorporated. DLCO, diffusion capacity for carbon monoxide; ILD, interstitial lung disease.

**Figure 3.**
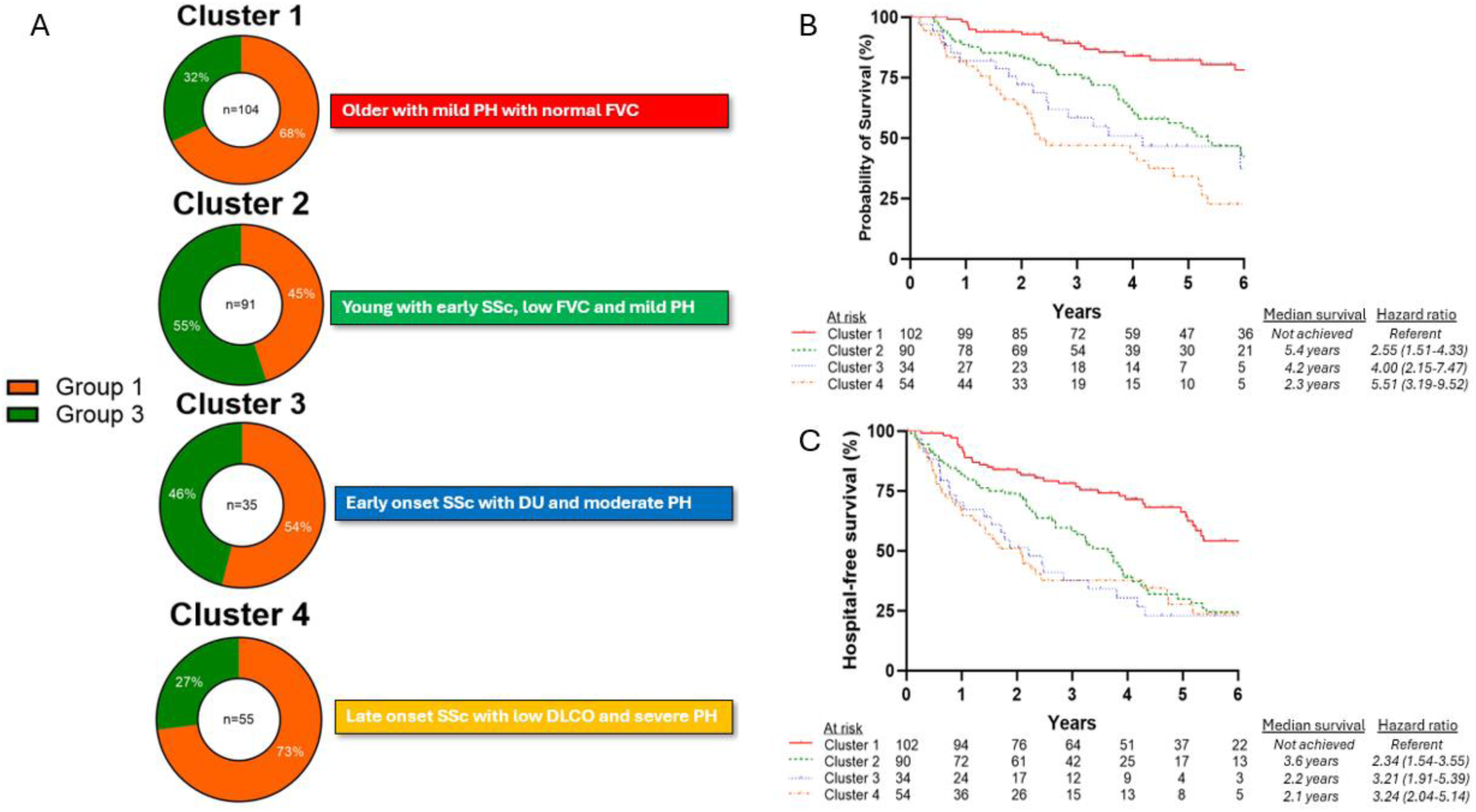
PHAROS derivation 4-cluster approach characteristics and outcomes. (A) Donut charts showing the proportion of patients who fulfill traditional group 1 and group 3 pulmonary hypertension classification. Text in colored bars represents baseline characteristic themes for each of the clusters. Overall survival (B) and hospitalization-free survival (C) for patients in each of the 4 clusters from the PHAROS derivation cohort.

**Table 2.** Baseline characteristics and outcomes for patients in the 4 different clusters from the PHAROS derivation cohort.

| **Variable** | **Cluster 1** | **Cluster 2** | **Cluster 3** | **Cluster 4** | ***p* value** |
|  | n=104 | n=91 | n=35 | n=55 |  |
|---|---|---|---|---|---|
| Age, years | 62 ± 9 | 51 ± 11 | 57 ± 11 | 62 ± 9 | <0.0001 |
| Sex, female | 100% | 64% | 76% | 83% | <0.0001 |
| Race |  |  |  |  | 0.06 |
| Non-Hispanic White | 78% | 64% | 79% | 81% |  |
| Non-Hispanic Black | 14% | 26% | 15% | 6% |  |
| SSc subtype |  |  |  |  | <0.0001 |
| Limited | 88% | 27% | 63% | 76% |  |
| Diffuse | 13% | 59% | 37% | 18% |  |
| Unclassified | 0% | 14% | 0% | 5% |  |
| Autoantibody |  |  |  |  |  |
| ACA | 38% | 7% | 35% | 47% | <0.0001 |
| Anti-Scl70 | 13% | 16% | 15% | 5% | 0.27 |
| Isolated nucleolar | 22% | 30% | 21% | 15% | 0.19 |
| SSc duration, years | 11 (6, 18) | 4 (2, 9) | 11 (7, 16) | 6 (2, 11) | 0.0001 |
| Digital ulcers | 0% | 0% | 100% | 0% | <0.0001 |
| ppFVC, %, | 81 (68, 91) | 69 (56, 80) | 75 (64, 94) | 75 (65, 89) | 0.0005 |
| ppDLCO, % | 44 (36, 54) | 34 (26, 46) | 37 (28, 44) | 33 (24, 40) | 0.0001 |
| FVC/DLCO ratio | 1.8 (1.5, 2.4) | 2.0 (1.6, 2.4) | 2.1 (1.7, 2.7) | 2.2 (1.6, 3.1) | 0.03 |
| 6MWD, m | 396 (318, 453) | 390 (307, 475) | 348 (249, 421) | 250 (141, 327) | 0.0001 |
| Oxygen need | 38% | 52% | 42% | 67% | 0.03 |
| CT fibrosis extent |  |  |  |  | 0.03 |
| None | 42% | 19% | 33% | 50% |  |
| Mild | 28% | 27% | 19% | 20% |  |
| Moderate | 28% | 37% | 33% | 20% |  |
| Severe | 3% | 16% | 14% | 10% |  |
| Echo estimated RVSP, mmHg | 45 (39, 54) | 50 (40, 60) | 63 (42, 77) | 79 (64, 89) | 0.0001 |
| Echo LVEF, %, | 62 (58, 65) | 60 (57, 63) | 57 (55, 60) | 60 (55, 65) | 0.049 |
| Echo pericardial effusion | 25% | 22% | 39% | 53% | 0.001 |
| mPAP, mmHg | 28 (25, 32) | 29 (26, 37) | 38 (27, 48) | 48 (44, 54) | 0.0001 |
| PAWP, mmHg | 11 (8, 13) | 10 (8, 12) | 10 (7, 12) | 9 (6, 11) | 0.006 |
| CO, L/min | 5.5 (4.6, 6.3) | 5.5 (4.6, 6.6) | 4.6 (3.5, 5.7) | 3.8 (2.8, 4.6) | 0.0001 |
| PVR, Wood units | 3.1 (2.4, 4.1) | 3.8 (2.7, 5.0) | 5.9 (3.6, 10.0) | 11.3 (7.6, 13.9) | 0.0001 |
| NT-proBNP or BNP category |  |  |  |  | <0.0001 |
| Low | 53% | 48% | 36% | 13% |  |
| Intermediate | 45% | 43% | 36% | 42% |  |
| High | 2% | 10% | 27% | 44% |  |
| Functional class |  |  |  |  | <0.0001 |
| One | 24% | 13% | 11% | 4% |  |
| Two | 54% | 35% | 46% | 22% |  |
| Three | 20% | 46% | 43% | 55% |  |
| Four | 1% | 5% | 0% | 20% |  |
| PH group |  |  |  |  | 0.001 |
| 1 | 68% | 45% | 54% | 73% |  |
| 3 | 32% | 55% | 46% | 27% |  |
| Initial PH therapy |  |  |  |  | <0.0001 |
| None | 29% | 21% | 17% | 7% |  |
| Monotherapy | 44% | 46% | 37% | 33% |  |
| Dual therapy | 24% | 25% | 31% | 29% |  |
| Combo with prostanoid | 3% | 8% | 14% | 31% |  |
| Median survival, years | Not achieved | 5.4 | 4.2 | 2.3 | <0.0001 |
| Median hospital-free survival, years | Not achieved | 3.6 | 2.2 | 2.1 | <0.0001 |

Abbreviations: 6MWD, 6-minute walk distance; ACA, anti-centromere; BNP, B-type natriuretic peptide; CO, cardiac output; CT, computed tomography; Echo, echocardiogram; LVEF, left ventricular ejection fraction; mPAP, mean pulmonary artery pressure; PAWP, pulmonary artery wedge pressure; PH, pulmonary hypertension; ppDLCO, percent predicted diffusion capacity; ppFVC, percent predicted forced vital capacity; PVR, pulmonary vascular resistance; RVSP, right ventricular systolic pressure; SSc, systemic sclerosis.
Data are shown as mean ± standard deviation, median (interquartile range), or percentages

Mortality increased stepwise for C2 (HR 2.55 [95% CI, 1.51-4.33]), C3 (HR 4.00 [95% CI, 2.17-7.47]), and C4 (HR 5.51 [95% CI, 3.19-9.52]) compared with C1 (Figure 3B). The relationship between cluster and hospitalization-free survival was similar to that for all-cause mortality, although C3 and C4 had similarly poor hospitalization-free survival (median of 2.2 and 2.1 years, respectively. Figure 3C). Results were unchanged when adjusted for FVC and initial PH-specific therapy intensity (*p*<0.0001 for survival and hospitalization-free survival).

#### Additional clusters

Because DLCO can reflect pulmonary vascular involvement in addition to ILD,^21^ we tested a 4-cluster model that included DLCO. Four distinct clusters emerged, with DLCO ranked fifth in relative variable importance (Supplemental Figure 7). A Sankey plot revealed that with DLCO included, 21% of patients in C1 from the 4-cluster strategy moved to the new C2, and 18% moved from C2 to the new C1 (Figure 2B). Traditional PH groups distributed much like they did in the original 4-cluster approach, with the highest proportion of group 1 PH patients in C1 and C4 (Supplemental Figure 8). Average cluster characteristics (Supplemental Table 2) were largely unchanged from the original 4-cluster model, although DLCO was higher in C1 and lower in C2. Kaplan-Meier survival curves showed a low mortality rate in C1, with less separation in survival and hospitalization-free survival for C2-4 (Figure 4A-B) compared with the original 4-cluster model (Figures 3B-C). Results were unchanged when adjusted for FVC and PH-specific therapy intensity (*p*<0.0001 for survival and hospitalization-free survival).

**Figure 4.**
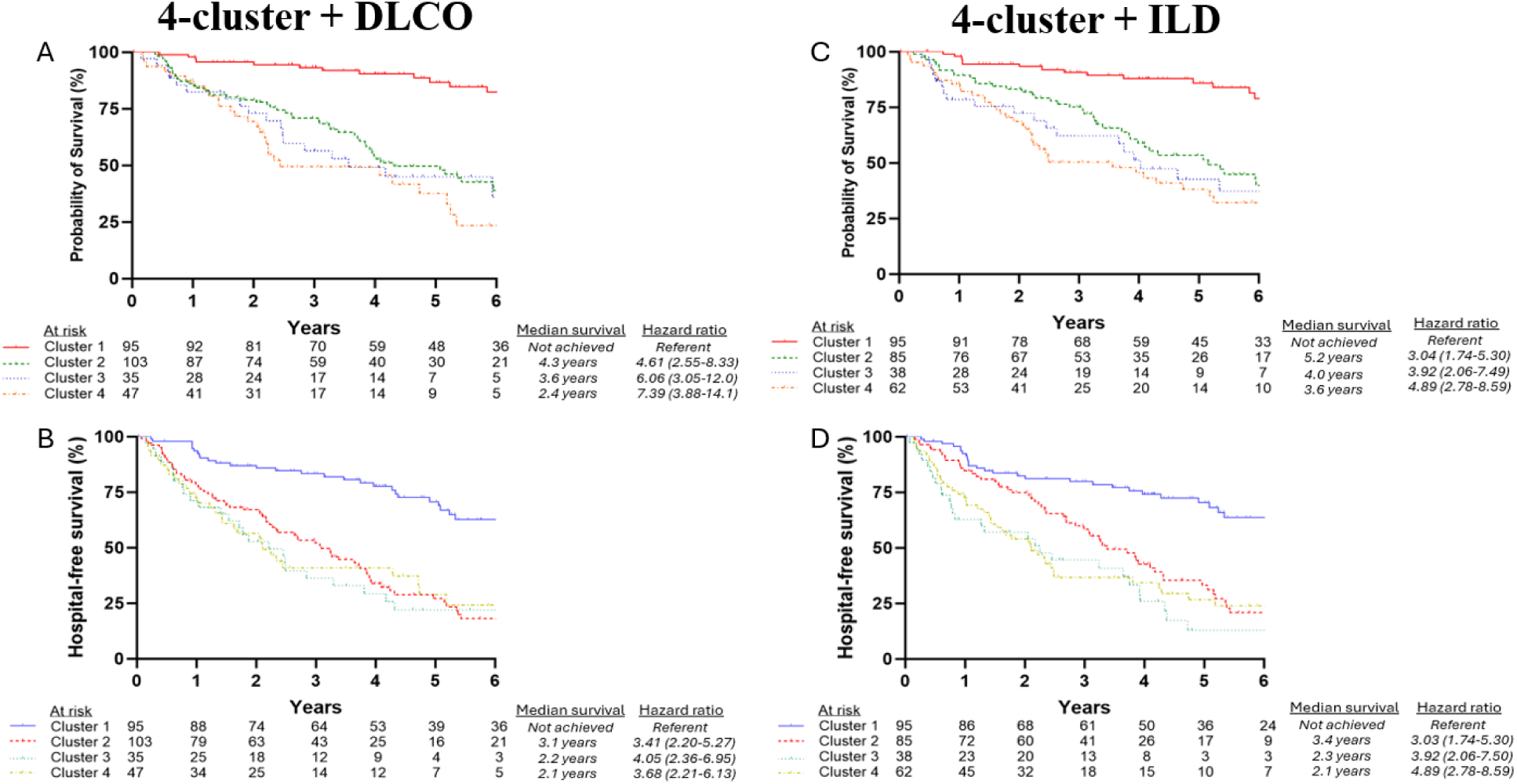
Outcomes for patients in each of the clusters from the PHAROS derivation cohort when defined by baseline characteristics + DLCO (A, B) or by baseline characteristics + ILD metrics (C, D). Overall survival (A, C) and hospital-free survival (B, D). DLCO, diffusion capacity for carbon monoxide; ILD, interstitial lung disease.

Lastly, when we added markers of ILD severity (FVC and CT fibrosis extent) to the 4-cluster + DLCO approach (Supplemental Figure 9A), there was substantial regrouping (Figure 2C). In this model, sex had the most relative variable importance weight (Supplemental Figure 9B). Clusters skewed heavily between traditional PH groups, with a preponderance of group 1 PH in C1 and C4, and group 3 PH in C2 and C3 (Supplemental Table 3, Supplemental Figure 10). Significant differences remained between clusters in overall survival and hospitalization-free survival (Figure 4C-D). Results were unchanged when adjusted for PH-specific therapy intensity (*p*<0.0001 for survival and hospitalization-free survival).

#### Cluster comparisons

All four of the cluster-based strategies had a higher C-index than the traditional PH classification scheme (Table 3, *p*<0.05), indicating superior discrimination of survival outcomes. The cluster-based strategies also were a better fit for survival (Table 3), as seen by the lower AIC values. The model with the best fit (i.e., lowest AIC) was the 4-cluster strategy. Importantly, adding ILD metrics (FVC and CT ILD extent) worsened fit of the survival data compared with the 4-cluster strategy alone.

**Table 3.** Performance characteristics (discrimination and model fit) of the model for overall survival between different classification strategies.

| **Model** | **C-index** | **Δ C-index** | **AIC<sup>b</sup>** | **Δ AIC<sup>c</sup>** |
|---|---|---|---|---|
| **PHAROS derivation cohort** |  |  |  |  |
| Traditional PH group | 0.57 | Referent | 1164.93 | Referent |
| 5-cluster | 0.67 | 0.1 | 1137.13 | -27.799 |
| 4-cluster | 0.69 | 0.12 | 1130.60 | -6.537 |
| 4-cluster + DLCO | 0.71 | 0.14 | 1131.45 | 0.848 |
| 4-cluster + ILD metrics | 0.68 | 0.11 | 1139.51 | 8.068 |
| **Johns Hopkins validation cohort** |  |  |  |  |
| Traditional PH group | 0.61 | Referent | 1077.58 | Referent |
| 4-cluster | 0.65 | 0.04 | 1072.52 | -5.057 |

Abbreviations: AIC, Akaike Information Criteria; Δ, difference; PH, pulmonary hypertension; DLCO, diffusion capacity for carbon monoxide; ILD, interstitial lung disease.
<sup>a</sup>C-indices are a measure of discrimination.
<sup>b</sup>AIC are used to assess the balance between fit and parsimony, with a lower AIC indicating a stronger fit to the data. Note that comparisons can only be made within cohorts (i.e., AIC values from the derivation cohort cannot be compared to the validation cohort).
<sup>c</sup>Δ AIC refers to the difference between two adjacent rows (e.g., the Δ AIC for the 4-cluster compared to the 5-cluster is -6.537, indicating a better fit of the data for the 4-cluster approach).

#### JHU cohort: traditional classification system for SSc-PH

The JHU cohort comprised 179 patients fitting traditional criteria for group 1 PH (n=79) and group 3 PH (n=100). As in the PHAROS cohort, JHU group 3 PH patients were younger and more likely to have anti-Scl70 antibody than those with group 1 PH but had similar mPAP and PVR (Supplemental Table 4). Over a cumulative risk period of 836 person-years, 118 patients died and 7 underwent lung transplant. Patients with group 3 PH had a shorter median transplant-free survival and survival free from transplant and hospitalization (Supplemental Figure 11).

#### JHU cohort: cluster validation

The weighted Gower clustering approach (Supplemental Table 5) demonstrated that most cluster-defining variables showed <20% relative difference between derivation and validation cohorts (Supplemental Table 6), although there were notable differences in PVR, age, and SSc duration. Traditional PH groups were distributed as shown in Supplemental Figure 12. The pattern of outcomes was similar in the derivation and validation cohorts for C1 (referent) and C4 (HR 2.84 [95% CI 1.17-4.73], Figure 5A). However, C2 in the validation cohort had worse transplant-free survival (HR 2.22 [95% CI 1.27-3.87] than C3 (HR 1.41 [95% CI, 0.90-2.21]).

**Figure 5.**
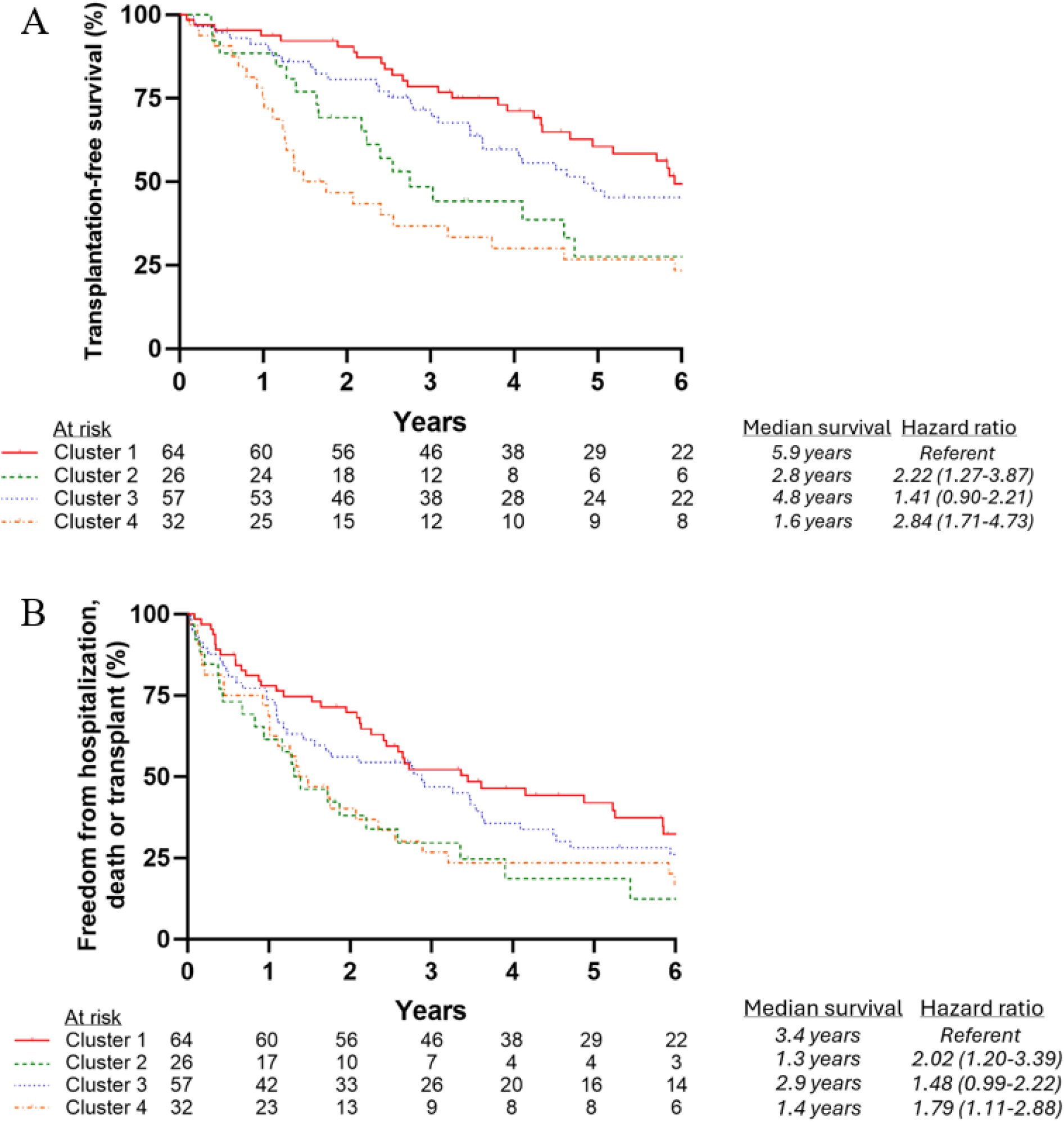
Transplant-free survival (A) and freedom from hospitalization, death, or transplant (B) for patients in each of the 4 clusters from the Johns Hopkins University validation cohort.

The 4-cluster approach had a higher C-index and lower AIC in the validation cohort than the traditional PH classification approach (Table 3). Similar to findings from the derivation cohort, the 4-cluster approach was less able to discriminate survival free from transplant and hospitalization, with overlapping curves for C2 and C4 (Figure 5B).

Both approaches underestimated absolute 3-year risk in the JHU cohort (O/E 1.23 for PH group; 1.21 for the 4-cluster model). For the 4-cluster model, relative risk differences were attenuated in the validation cohort, consistent with the reordering of C2 and C3 described above (Supplemental Figure 13A; calibration slope 0.43, 95% CI 0.16–0.70; a slope of 1 indicates identical relative risk). The PH group calibration slope was 1.12 (Supplemental Figure 13B; 95% CI 0.37–1.86). Re-estimating the baseline hazard in JHU while retaining PHAROS relative hazards restored calibration-in-the-large (Supplemental Figure 13B and 13D. O/E 1.00 and 1.02, respectively), indicating that the systematic underestimation of risk reflected a higher baseline risk in the validation cohort.

## Discussion

Using two carefully characterized SSc-PH cohorts, we derived an ML-based categorization approach that identified distinct clusters which outperformed the traditional group 1 and group 3 PH classification scheme in predicting clinically relevant patient outcomes. Notably, this approach did not incorporate ILD presence or severity. Cluster membership and associated prognosis were driven in large part by DU presence, age, and hemodynamic severity. This study demonstrates the prognostic advantage of multidimensional clinical phenotyping over simplified binary ILD-based classification of SSc-PH.

SSc is a complex autoimmune condition with a high rate of concomitant PH that has heterogeneous etiologies.^22^ An individual patient may have overlapping features of pulmonary arterial vasculopathy, hypoxic pulmonary vasoconstriction, left-heart disease, and venule obliteration.^23^ Recently, the Task Force Report from the 7^th^ World Symposium on PH (WSPH) declared that distinguishing between groups 1 and 3 in SSc-PH is “somewhat arbitrary.”^14^ Improved categorization of SSc-PH phenotypes may lead to improved prognostication and treatment decisions, which could subsequently narrow the survival gap^7,9,24^ that exists between those labeled as having group 1 and group 3 PH.

Unsupervised clustering is intended to group similar patients into distinct clusters. This approach has been used in the pulmonary vascular disease field to identify unique groups within idiopathic PAH,^25^ as well as across the five WSPH classification groups.^26^ The prior attempt to use K-means clustering to identify phenotypes of SSc-PH patients was based solely on FVC, DLCO, PVR, and the presence/extent of ILD on HRCT.^8^ Although DLCO was identified as an important variable that modified risk, the clustering recapitulated group 1 PH (absent or limited ILD) and group 3 PH (extensive ILD) because only traditional factors were used as clustering variables. We took an alternative approach by initially excluding FVC, DLCO, and HRCT ILD extent to discover clusters that transcended traditional definitions of PH groups, and then iteratively added these variables to determine the incremental prognostic value. The 4-cluster approach, which incorporated baseline demographic, clinical, and hemodynamic variables, had similar discrimination but a better model fit to determine prognosis than approaches that included ILD metrics. Although the 4-cluster + DLCO approach performed similarly to the 4-cluster model, we chose the latter for validation because it was more parsimonious and had a more balanced separation between survival curves (Figure 3B) than the model with DLCO (Figure 4A).

DUs emerged as the variable with the greatest weight for determining membership in the 5-cluster, 4-cluster, and 4-cluster + DLCO iterations. In fact, in the 4-cluster iteration, all patients with a history of DUs were contained within C3. In the derivation cohort, this cluster had the second worst survival and a similarly poor hospitalization-free survival compared with C4, despite having less severe PH, a lower NT-proBNP, and better functional class than patients in C4. Some studies have reported DUs as a risk factor for PAH development in patients with SSc.^27,28^ Our data suggest that the presence of DUs in SSc-PH may identify patients with a vasculopathic phenotype at risk for adverse outcomes, either from PH itself or other cardiovascular diseases. PVR and mPAP were also key determinants of cluster membership and were most severely increased in C4 patients, who had the worse survival. In contrast, C2, which had the highest proportion of traditionally defined patients with group 3 PH, lowest median FVC, and greatest extent of ILD, had the second-best survival. Although survival was previously shown to be worse in patients with SSc and group 3 PH than in patients with group 1 SSc-PAH,^3,7^ neither FVC nor ILD were independent predictors of death when SSc-PH patients were combined across the WSPH spectrum.^29,30^ Collectively, these findings suggest that hemodynamic severity is more prognostically relevant than ILD in SSc-PH.

The derivation and validation cohort had notable differences; the validation cohort had a higher proportion of Group 3 PH patients, males, Black patients, DUs, and worse functional class. These demographic characteristics, known to associate with worse outcomes in SSc,^31–33^ may contribute to the lower overall survival in the validation cohort despite similar elevations in PVR. Consistent with this, classification approaches underestimated absolute risk in JHU, and re-estimating the baseline hazard restored calibration-in-the-large, indicating a higher baseline risk in the validation cohort for a given phenotype. Although most variables had a <10% relative difference between cohorts within each cluster, there were notable differences in hemodynamic severity amongst C2 and C3: PVR was higher in C2 and lower in C3 in the validation cohort than the derivation cohort, and C2 validation patients were, on average, older (Supplemental Table 6). These differences may explain the discordant survival ordering of C2 and C3 between cohorts. Nonetheless, the lowest- and highest-risk clusters replicated in an independent cohort with a different case mix, suggesting that the clusters capture reproducible risk even where the boundaries between intermediate phenotypes are less distinct.

Our study has limitations. Clustering was based on variables available in the two databases. Whether additional parameters (e.g., cardiac MRI, cardiopulmonary exercise testing) would be informative is unknown. We selected K-means for computational efficiency and clinical applicability without exploring other clustering methods. Unlike latent class analysis, K-means assigns patients to definitive clusters, which is essential for clinical application. It also optimizes within-cluster homogeneity, generates interpretable centroids, and enables iterative refinement, whereas hierarchical clustering is irreversible. We determined the optimal number of clusters with the elbow method, which has a subjective component. However, we used the 5-clusters determined by the elbow method as a starting point, with an *a priori* planned iterative approach. Although data related to transplantation was not available in PHAROS, less than 4% of the JHU cohort had lung transplant as an outcome, so this cohort difference was unlikely to influence interpretation of risk ordering and cluster reproducibility. We focused on SSc patients with precapillary PH because this phenotype is treatable; how clustering would change if group 2 PH patients were included is unknown. Furthermore, since there is no agreed upon definition of what constitutes a “sufficient” amount of ILD to label someone as group 3 PH, we used a working definition of group 1 and group 3 SSc-PH used previously in PHAROS analyses, and whether CT-based definitions using semi-quantitative or quantitative CT scoring systems perform differently is unknown. And while we demonstrated that this cluster-based approach outperformed the traditional PH SSc-PH classification scheme in determining prognosis, an ILD-based approach may still have clinical value for determining PH etiology in individual patients.

Our study also has strengths. We included 464 SSc-PH patients enrolled in centers across the United States, a large sample size for a rare disease. We applied an iterative approach to clustering that enabled us to assess the added benefit (or detriment) of including DLCO, FVC, and ILD extent as clustering variables and to disentangle the complex relationship between ILD and hemodynamic severity on outcomes. An additional strength of this study is external validation in an independent cohort with a different case mix, in which the lowest- and highest-risk clusters retained their prognostic positions and discrimination was preserved. Systematic underestimation of absolute risk in the validation cohort was corrected by recalibrating the baseline hazard, suggesting that the cluster-based risk gradient can be adapted to new settings.

The novel method we used for external validation lends itself to a simple calculator, based on widely available clinical parameters, that prospectively assigns individual cluster membership, and could report each patient’s distance to all cluster centroids, flagging those whose assignment between adjacent clusters is uncertain.

## Conclusion

Using unsupervised ML, we derived four prognostically distinct SSc-PH clusters, characterized by DU history, age, hemodynamics, and SSc disease characteristics, whose lowest- and highest-risk phenotypes were reproduced in an independent cohort. Adding ILD-related variables worsened model fit without improving risk stratification, suggesting that ILD severity contributes little prognostic information beyond hemodynamic and SSc disease characteristics. Future studies should evaluate cluster assignment confidence in new patients, assess whether cluster-based classification predicts therapeutic response across the continuum of SSc-PH, and determine whether local recalibration is needed before clinical application.

## Funding

The authors received no funding for this work.

## Acknowledgments

The authors would like to thank Bahareh Mondaloo for her assistance in the statistical analysis and William Oldham for his help with the cluster validation methods.

## Data availability

Limited data set available on reasonable request

## Notes

### Competing Interest Statement

The authors have declared no competing interest.

### Author Declarations

Institutional review board approval was attained for this analysis (JHU IRB #00423521).

## References

1. Coghlan JG, Denton CP, Grünig E, et al. Evidence-based detection of pulmonary arterial hypertension in systemic sclerosis: the DETECT study. Ann Rheum Dis. Jul 2014;73(7):1340–9. doi:10.1136/annrheumdis-2013-203301

2. Young A, Vummidi D, Visovatti S, et al. Prevalence, Treatment, and Outcomes of Coexistent Pulmonary Hypertension and Interstitial Lung Disease in Systemic Sclerosis. *A*rthritis Rheumatol. Aug 2019;71(8):1339–1349. doi:10.1002/art.40862

3. Moinzadeh P, Bonella F, Oberste M, et al. Impact of Systemic Sclerosis-Associated Interstitial Lung Disease With and Without Pulmonary Hypertension on Survival: A Large Cohort Study of the German Network for Systemic Sclerosis. Chest. Aug 13 2023;doi:10.1016/j.chest.2023.08.013

4. Steele R, Hudson M, Lo E, Baron M. Clinical decision rule to predict the presence of interstitial lung disease in systemic sclerosis. Arthritis Care Res (Hoboken). Apr 2012;64(4):519–24. doi:10.1002/acr.21583

5. Suliman YA, Dobrota R, Huscher D, et al. Brief Report: Pulmonary Function Tests: High Rate of False-Negative Results in the Early Detection and Screening of Scleroderma-Related Interstitial Lung Disease. Arthritis Rheumatol. Dec 2015;67(12):3256–61. doi:10.1002/art.39405

6. Fischer A, Swigris JJ, Bolster MB, et al. Pulmonary hypertension and interstitial lung disease within PHAROS: impact of extent of fibrosis and pulmonary physiology on cardiac haemodynamic parameters. Clin Exp Rheumatol. Nov-Dec 2014;32(6 Suppl 86):S-109-14.

7. Mathai SC, Hummers LK, Champion HC, et al. Survival in pulmonary hypertension associated with the scleroderma spectrum of diseases: impact of interstitial lung disease. Arthritis Rheum. Feb 2009;60(2):569–77. doi:10.1002/art.24267

8. Launay D, Montani D, Hassoun PM, et al. Clinical phenotypes and survival of pre-capillary pulmonary hypertension in systemic sclerosis. PLoS One. 2018;13(5):e0197112. doi:10.1371/journal.pone.0197112

9. Chauvelot L, Gamondes D, Berthiller J, et al. Hemodynamic Response to Treatment and Outcomes in Pulmonary Hypertension Associated With Interstitial Lung Disease Versus Pulmonary Arterial Hypertension in Systemic Sclerosis: Data From a Study Identifying Prognostic Factors in Pulmonary Hypertension Associated With Interstitial Lung Disease. Arthritis Rheumatol. Feb 2021;73(2):295–304. doi:10.1002/art.41512

10. Hassan HJ, Naranjo M, Ayoub N, et al. Improved Survival for Patients with Systemic Sclerosis- associated Pulmonary Arterial Hypertension: The Johns Hopkins Registry. Am J Respir Crit Care Med. Feb 1 2023;207(3):312–322. doi:10.1164/rccm.202204-0731OC

11. Waxman A, Restrepo-Jaramillo R, Thenappan T, et al. Inhaled Treprostinil in Pulmonary Hypertension Due to Interstitial Lung Disease. N Engl J Med. Jan 28 2021;384(4):325–334. doi:10.1056/NEJMoa2008470

12. Nathan SD, Barbera JA, Gaine SP, et al. Pulmonary hypertension in chronic lung disease and hypoxia. Eur Respir J. Jan 2019;53(1) doi:10.1183/13993003.01914-2018

13. Humbert M, Kovacs G, Hoeper MM, et al. 2022 ESC/ERS Guidelines for the diagnosis and treatment of pulmonary hypertension. Eur Heart J. Oct 11 2022;43(38):3618–3731. doi:10.1093/eurheartj/ehac237

14. Shlobin OA, Adir Y, Barbera JA, et al. Pulmonary hypertension associated with lung diseases. Eur Respir J. Oct 2024;64(4) doi:10.1183/13993003.01200-2024

15. LeRoy EC, Black C, Fleischmajer R, et al. Scleroderma (systemic sclerosis): classification, subsets and pathogenesis. J Rheumatol. Feb 1988;15(2):202–5.

16. Benza RL, Kanwar MK, Raina A, et al. Development and Validation of an Abridged Version of the REVEAL 2.0 Risk Score Calculator, REVEAL Lite 2, for Use in Patients With Pulmonary Arterial Hypertension. Chest. Jan 2021;159(1):337–346. doi:10.1016/j.chest.2020.08.2069

17. Goh NS, Desai SR, Veeraraghavan S, et al. Interstitial lung disease in systemic sclerosis: a simple staging system. Am J Respir Crit Care Med. Jun 1 2008;177(11):1248–54. doi:10.1164/rccm.200706-877OC

18. Thorndike RL. Who belongs in the family? Psychometrika. 1953;18(4):267–276.

19. Gower JC. A General Coefficient of Similarity and Some of Its Properties. Biometrics. 1971;27(4):857–871.

20. Burnham KP, Anderson DR. Model selection and multimodel inference: A practical information-theoretic approach. 2nd ed. Springer-Verlag; 2002.

21. Zisman D, Sahay S, Bandyopadhyay D, et al. Screening for Pulmonary Hypertension in Interstitial Lung Disease: Preliminary Results from the PHINDER Study. Adv Ther. May 2026;43(5):2071–2089. doi:10.1007/s12325-026-03508-4

22. Launay D, Sobanski V, Hachulla E, Humbert M. Pulmonary hypertension in systemic sclerosis: different phenotypes. Eur Respir Rev. Sep 30 2017;26(145) doi:10.1183/16000617.0056-2017

23. Dorfmüller P, Humbert M, Perros F, et al. Fibrous remodeling of the pulmonary venous system in pulmonary arterial hypertension associated with connective tissue diseases. Hum Pathol. Jun 2007;38(6):893–902. doi:10.1016/j.humpath.2006.11.022

24. Morrisroe K, Hansen D, Stevens W, et al. Predictors and prognosis of pulmonary hypertension complicating interstitial lung disease in systemic sclerosis. Rheumatology (Oxford). Dec 1 2025;64(Si):Si140–si148. doi:10.1093/rheumatology/keae166

25. Hoeper MM, Pausch C, Grünig E, et al. Idiopathic pulmonary arterial hypertension phenotypes determined by cluster analysis from the COMPERA registry. J Heart Lung Transplant. Dec 2020;39(12):1435–1444. doi:10.1016/j.healun.2020.09.011

26. Tondo P, Tricarico L, Galgano G, et al. Utility of Clustering in Mortality Risk Stratification in Pulmonary Hypertension. Bioengineering (Basel). Apr 11 2025;12(4)doi:10.3390/bioengineering12040408

27. Mihai C, Landewé R, van der Heijde D, et al. Digital ulcers predict a worse disease course in patients with systemic sclerosis. Ann Rheum Dis. Apr 2016;75(4):681–6. doi:10.1136/annrheumdis-2014-205897

28. Cacciapaglia F, De Angelis R, Ferri C, et al. Pulmonary Arterial Hypertension Incidence in Patients With Systemic Sclerosis Treated With Bosentan for Digital Ulcers: Evidence From the SPRING-SIR Registry. J Rheumatol. Apr 1 2025;52(4):375–382. doi:10.3899/jrheum.2024-0750

29. Smith H, Thompson AAR, Akil M, et al. The spectrum of systemic sclerosis-associated pulmonary hypertension: Insights from the ASPIRE registry. J Heart Lung Transplant. Oct 2024;43(10):1629–1639. doi:10.1016/j.healun.2024.06.007

30. Guillén-Del-Castillo A, Meseguer ML, Fonollosa-Pla V, et al. Impact of interstitial lung disease on the survival of systemic sclerosis with pulmonary arterial hypertension. Sci Rep. Mar 28 2022;12(1):5289. doi:10.1038/s41598-022-09353-z

31. Chung L, Domsic RT, Lingala B, et al. Survival and predictors of mortality in systemic sclerosis-associated pulmonary arterial hypertension: outcomes from the pulmonary hypertension assessment and recognition of outcomes in scleroderma registry. Arthritis Care Res (Hoboken). Mar 2014;66(3):489–95. doi:10.1002/acr.22121

32. Gelber AC, Manno RL, Shah AA, et al. Race and association with disease manifestations and mortality in scleroderma: a 20-year experience at the Johns Hopkins Scleroderma Center and review of the literature. Medicine (Baltimore). Jul 2013;92(4):191–205. doi:10.1097/MD.0b013e31829be125

33. Zheng Y, Jin W, Zheng Z, et al. Prediction of prognosis in patients with systemic sclerosis based on a machine-learning model. Clin Rheumatol. Aug 2024;43(8):2573–2584. doi:10.1007/s10067-024-07039-7

