## Supplemental Methods and Data for "Unsupervised machine learning identifies prognostic phenotypes of systemic sclerosis-associated pulmonary hypertension: derivation and external validation"

#### *Scaling of variables for PHAROS derivation cohort*

Continuous variables were standardized to mean=0, SD=1 using PHAROS derivation cohort parameters. Categorical variables (sex, SSc subtype, digital ulcers) were binary-encoded (0/1). Ordinal variables (functional class) were numerically coded. Variable scaling and encoding were performed identically across all clustering iterations to ensure consistency.

#### *Justification for Gower's distance for validation*

We selected Gower's distance over alternative approaches (e.g., Euclidean distance on binary-encoded variables, K-means re-application to validation cohort) for the following reasons: (1) it appropriately handles mixed variable types (continuous, ordinal, categorical) without arbitrary recoding that loses information; (2) it is robust to scale differences inherent in mixed data; (3) it allows principled missing data handling through variable renormalization; and (4) it is well-established for medical clustering validation and enables reproducible assignment of patients to predefined cluster prototypes.

#### *Variable weighting scheme*

Variable importance was quantified using F-statistics from one-way ANOVA in the derivation cohort:

$$F = [\text{Between-Cluster Sum of Squares} / (k-1)] / [\text{Within-Cluster Sum of Squares} / (N-k)]$$

F-statistics measure the proportion of variance in each variable explained by cluster membership. Variables were normalized by dividing each F-statistic by the sum of all F-statistics, yielding weights that sum to 10 for interpretability. This weighting directly incorporates cluster discriminatory information from the derivation data and avoids ad hoc weight assignments.

#### *Cluster centroid definitions*

Centroids were defined as follows:

- **Continuous variables** (age, SSc duration, hemodynamic/echocardiographic parameters): cluster-specific means
- **Categorical/binary variables** (sex, cutaneous subtype, digital ulcers): cluster-specific proportions (range: 0-1 for sex and digital ulcers, 1-2 for subtype)

Proportion-based definitions were selected over mode-based definitions because they better capture within-cluster heterogeneity and allow detection of meaningful phenotypic variation between derivation and validation cohorts. For example, if derivation Cluster 2 had 60% female patients, the centroid is defined as sex=0.60, allowing a validation patient with sex=0.69 (69% female based on patient count in that cluster assignment) to show measurable deviation from the derivation phenotype.

#### *Similarity and distance calculation*

For each validation patient-cluster pair, weighted Gower similarity was calculated as:

**Similarity = $\Sigma(w_i \times s_i) / \Sigma w_i$**

where $w_i$ = normalized weight for variable i, and $s_i$ = similarity score:

**Continuous variables:**
$s_i$ = 1 - (|patient_value - centroid_value| / variable_range)

**Ordinal variables (WHO functional class):**
$s_i$ = 1 - (|patient_value - centroid_value| / max_ordinal_range)

**Categorical/binary variables:**
$s_i$ = 1 - (|patient_value - centroid_proportion| / range)

All similarity scores are standardized to [0, 1], where 1=perfect match. Distance = 1 - Similarity. Each validation patient was assigned to the cluster with minimum distance (maximum similarity).

#### *Missing Data Handling in Validation Cohort*

For patients with missing values, weights were renormalized:

**w_i_renormalized = $w_i$ / $\Sigma$(w for non-missing variables)**

This prevents missing data from artificially penalizing distance calculations. For example, a patient missing DLCO is not disadvantaged relative to patients with complete data; instead, the remaining variables' weights are adjusted upward proportionally.

#### *Validation Assessment Metrics*

1. **Phenotypic Fidelity**: For each variable and cluster, we calculated:
   - Absolute difference: |validation_mean - derivation_mean|
   - Relative percent difference: |(validation_mean - derivation_mean) / derivation_mean| × 100%

Variables with <20% relative difference were considered well-preserved, as this is a clinically reasonable threshold reflecting <1 SD deviation for most variables.

2. **Clinical Interpretability**: Cluster centroids were examined to ensure that phenotypic characteristics remained distinct between clusters and clinical phenotypes aligned with expected SSc-PH subsets (e.g., Cluster 3 characterized by digital ulcers).

#### *Model calibration*

Calibration was assessed at a prespecified period of 3 years, which was chosen to reflect clinically important mid-term outcomes and to ensure adequate patient follow-up. For each classification approach (PH group, 5-cluster, 4-cluster, 4-cluster + DLCO, and 4-cluster + ILD), a Cox proportional hazards model was fit in the PHAROS derivation cohort with classification entered as a categorical predictor. The predicted 3-year risk of the outcome for each patient was calculated as $1 - S_0(3)^{\exp(LP)}$, where LP is the linear predictor and $S_0(3)$ is the baseline survival at 3 years estimated from the derivation model. Observed 3-year risk in each class was estimated as 1 minus the Kaplan-Meier survival estimate, with 95% confidence intervals based on the log-log transformation. Calibration plots show observed against predicted 3-year risk for each class, with the line of identity indicating perfect calibration. Calibration-in-the-large was summarized as the ratio of the observed 3-

year risk in the full cohort (1 − Kaplan-Meier) to the mean predicted 3-year risk (O/E ratio), where values above 1 indicate underestimation and values below 1 overestimation of risk.

External validation was performed in the JHU cohort for the PH group and 4-cluster models, using the outcome of death or lung transplantation. Initially, the PHAROS regression coefficients and PHAROS baseline survival were applied unchanged to JHU patients to generate predicted risks. The calibration slope was estimated by fitting a Cox model in JHU with the PHAROS-derived LP as the sole covariate. A slope of 1 indicates that relative hazards estimated in the derivation cohort are reproduced in the validation cohort. A slope below 1 indicates that they are overstated, with predictions too extreme. The calibration slope was not reported for the derivation cohort because it equals 1 by construction. To separate miscalibration due to differences in baseline risk from miscalibration of the relative hazards, the models were recalibrated in JHU. Since outcomes were generally worse in JHU cohort, the baseline survival at 3 years was re-estimated in JHU using the Breslow estimator, with the PHAROS LP held fixed. This updates the baseline risk only and leaves the calibration slope unchanged.

### Supplemental Data

**Supplemental Table 1.** Baseline characteristics and outcomes for patients within each cluster generated from the 5-cluster approach using the PHAROS derivation cohort

| Variable | Cluster 1 | Cluster 2 | Cluster 3 | Cluster 4 | Cluster 5 | p value |
|---|---|---|---|---|---|---|
| | n=106 | n=60 | n=38 | n=29 | n=52 | |
| Age (years) | 62 ± 9 | 50 ± 10 | 57 ± 10 | 55 ± 10 | 62 ± 9 | <0.0001 |
| Sex (% female) | 100% | 100% | 0% | 86% | 88% | <0.0001 |
| Race (%) | | | | | | 0.003 |
| Non-Hispanic White | 77% | 55% | 84% | 79% | 80% | |
| Non-Hispanic Black | 12% | 35% | 13% | 14% | 6% | |
| SSc subtype (%) | | | | | | <0.0001 |
| Limited | 90% | 8% | 47% | 69% | 78% | |
| Diffuse | 10% | 73% | 47% | 31% | 15% | |
| Unclassified | 0% | 19% | 5% | 0% | 6% | |
| Autoantibody (%) | | | | | | |
| ACA | 67% | 4% | 5% | 61% | 50% | <0.0001 |
| Anti-Scl70 | 13% | 13% | 22% | 14% | 6% | 0.28 |
| Isolated nucleolar | 22% | 27% | 32% | 24% | 13% | 0.25 |
| SSc duration (years) | 11 (6, 18) | 4 (1, 8) | 6 (2, 10) | 12 (7, 16) | 5 (2, 15) | <0.0001 |
| Digital ulcers (%) | 1% | 2% | 11% | 100% | 0% | <0.0001 |
| ppFVC (%) | 80 (68, 91) | 68 (52, 80) | 70 (59, 79) | 78 (65, 96) | 75 (66, 89) | 0.0009 |
| ppDLCO (%) | 43 (36, 54) | 33 (25, 43) | 37 (29, 54) | 36 (27, 43) | 33 (25, 40) | 0.0001 |
| FVC/DLCO ratio | 1.8 (1.5, 2.4) | 2.0 (1.8, 2.4) | 1.8 (1.4, 2.2) | 2.3 (1.7, 2.7) | 2.2 (1.6, 3.0) | 0.01 |
| 6MWD (m) | 393 (311, 440) | 391 (291, 467) | 383 (274, 494) | 354 (245, 425) | 250 (183, 327) | 0.0001 |
| Oxygen need (%) | 41% | 44% | 59% | 42% | 66% | 0.09 |
| CT fibrosis extent (%) | | | | | | 0.07 |
| None | 38% | 29% | 11% | 39% | 51% | |
| Mild | 29% | 18% | 32% | 22% | 21% | |
| Moderate | 29% | 39% | 36% | 28% | 18% | |
| Severe | 5% | 13% | 21% | 3% | 9% | |
| Echo estimated RVSP (mmHg) | 45 (39, 54) | 52 (41, 60) | 48 (40, 55) | 64 (48, 77) | 79 (65, 89) | <0.0001 |
| Echo LVEF (%) | 60 (50, 63) | 60 (57, 65) | 60 (60, 63) | 55 (55, 60) | 60 (55, 65) | 0.02 |
| Echo pericardial effusion (%) | 23% | 24% | 21% | 46% | 53% | 0.001 |
| mPAP (mmHg) | 29 (25, 32) | 30 (26, 39) | 29 (26, 34) | 40 (31, 50) | 49 (45, 54) | 0.0001 |
| PAWP (mmHg) | 11 (8, 13) | 10 (8, 12) | 10 (7, 12) | 10 (7, 11) | 9 (6, 11) | 0.001 |
| CO (L/min) | 5.5 (4.6, 6.3) | 5.3 (4.2, 6.3) | 5.8 (4.9, 6.8) | 4.5 (3.5, 5.3) | 3.7 (2.8, 4.5) | 0.0001 |
| PVR (Wood units) | 3.1 (2.4, 4.4) | 4.0 (2.9, 3.4) | 3.8 (2.5, 4.7) | 6.5 (4.8, 10.9) | 11.4 (8.4, 14.0) | 0.0001 |

| | | | | | | |
|---|---|---|---|---|---|---|
| NT-proBNP or BNP category (%) | | | | | | <0.0001 |
| Low | 52% | 46% | 53% | 33% | 12% | |
| Intermediate | 45% | 42% | 47% | 33% | 42% | |
| High | 4% | 13% | 0% | 33% | 47% | |
| Functional class (%) | | | | | | <0.0001 |
| One | 21% | 18% | 16% | 7% | 4% | |
| Two | 56% | 32% | 37% | 45% | 21% | |
| Three | 21% | 47% | 57% | 48% | 58% | |
| Four | 2% | 3% | 10% | 0% | 17% | |
| PH Group (%) | | | | | | <0.0001 |
| One | 66% | 50% | 34% | 62% | 77% | |
| Three | 34% | 50% | 66% | 38% | 23% | |
| Initial PH therapy (%) | | | | | | <0.0001 |
| None | 27% | 23% | 21% | 17% | 6% | |
| Monotherapy | 45% | 45% | 45% | 35% | 33% | |
| Dual therapy | 25% | 22% | 32% | 31% | 29% | |
| Combo with prostanoid | 3% | 10% | 3% | 17% | 33% | |
| Median survival (years) | Not achieved | 5.4 | 5.3 | 3.6 | 2.3 | <0.0001 |
| Median hospital-free survival (years) | 6.0 | 3.7 | 3.6 | 1.8 | 2.1 | <0.0001 |

Abbreviations: 6MWD, 6-minute walk distance; ACA, anti-centromere; BNP, B-type natriuretic peptide; CO, cardiac output; CT, computed tomography; Echo, echocardiogram; LVEF, left ventricular ejection fraction; mPAP, mean pulmonary artery pressure; PAWP, pulmonary artery wedge pressure; PH, pulmonary hypertension; ppDLCO, percent predicted diffusion capacity; ppFVC, percent predicted forced vital capacity; PVR, pulmonary vascular resistance; RVSP, right ventricular systolic pressure; SSc, systemic sclerosis.

Data are shown as mean ± standard deviation, median (interquartile range), or percentages

**Supplemental Table 2.** Baseline characteristics and outcomes for patients within each cluster generated from the 4-cluster + DLCO approach using the PHAROS derivation cohort.

| Variable | Cluster 1 | Cluster 2 | Cluster 3 | Cluster 4 | p value |
| --- | --- | --- | --- | --- | --- |
| | n=97 | n=105 | n=36 | n=47 | |
| Age (years) | 59 ± 10 | 55 ± 12 | 57 ± 11 | 62 ± 10 | 0.001 |
| Sex (% female) | 91% | 76% | 77% | 85% | 0.03 |
| Race (%) | | | | | 0.03 |
| Non-Hispanic White | 77% | 67% | 80% | 80% | |
| Non-Hispanic Black | 13% | 25% | 14% | 4% | |
| SSc subtype (%) | | | | | <0.0001 |
| Limited | 82% | 38% | 64% | 79% | |
| Diffuse | 18% | 50% | 36% | 15% | |
| Unclassified | 0% | 13% | 0% | 6% | |
| Autoantibody (%) | | | | | |
| ACA | 35% | 12% | 37% | 51% | <0.0001 |
| Anti-Scl70 | 14% | 14% | 14% | 6% | 0.56 |
| Isolated nucleolar | 26% | 26% | 25% | 15% | 0.48 |
| SSc duration (years) | 11<br>(6, 18) | 5<br>(2, 10) | 12<br>(7, 18) | 7<br>(1, 15) | 0.0001 |
| Digital ulcers (%) | 0% | 0% | 100% | 0% | <0.0001 |
| ppFVC (%) | 84<br>(68, 95) | 69<br>(52, 79) | 77<br>(65, 92) | 78<br>(67, 90) | 0.0001 |
| ppDLCO (%) | 48<br>(41, 60) | 29<br>(22, 37) | 37<br>(28, 44) | 36<br>(30, 46) | 0.0001 |
| FVC/DLCO ratio | 1.6<br>(1.3, 2.0) | 2.3<br>(1.8, 2.9) | 2.1<br>(1.7, 2.7) | 2.1<br>(1.5, 2.7) | 0.0001 |
| 6MWD (m) | 405<br>(340, 472) | 365<br>(375, 433) | 339<br>(240, 421) | 244<br>(141, 327) | 0.0001 |
| Oxygen need (%) | 32% | 59% | 40% | 67% | 0.001 |
| CT fibrosis extent (%) | | | | | 0.03 |
| None | 39% | 23% | 50% | 42% | |
| Mild | 32% | 22% | 20% | 28% | |
| Moderate | 27% | 38% | 20% | 28% | |
| Severe | 2% | 17% | 10% | 3% | |
| Echo estimated RVSP (mmHg) | 44<br>(39, 53) | 52<br>(41, 61) | 63<br>(42, 77) | 82<br>(70, 90) | 0.0001 |
| Echo LVEF (%) | 60<br>(58, 65) | 60<br>(57, 65) | 57<br>(55, 62) | 60<br>(55, 65) | 0.14 |
| Echo pericardial effusion (%) | 18% | 29% | 39% | 56% | <0.0001 |
| mPAP (mmHg) | 28<br>(25, 31) | 30<br>(27, 37) | 38<br>(28, 48) | 50<br>(45, 55) | 0.0001 |
| PAWP (mmHg) | 11<br>(9, 13) | 10<br>(7. 12) | 10<br>(7, 12) | 9<br>(6, 11) | 0.0001 |
| CO (L/min) | 5.7<br>(4.8, 6.5) | 5.1<br>(4.5, 6.3) | 4.6<br>(3.5, 5.7) | 3.6<br>(2.8, 4.5) | 0.0001 |
| PVR (Wood units) | 2.9 | 4.1 | 6.0 | 11.5 | 0.0001 |

| | | | | | |
|---|---|---|---|---|---|
| | (2.2, 3.8) | (3.1, 5.7) | (3.7, 9.1) | (9.1, 15.0) | |
| NT-proBNP or BNP category (%) | | | | | <0.0001 |
| Low | 54% | 45% | 36% | 13% | |
| Intermediate | 46% | 45% | 36% | 38% | |
| High | 0% | 10% | 27% | 49% | |
| Functional class (%) | | | | | <0.0001 |
| One | 34% | 4% | 11% | 4% | |
| Two | 52% | 35% | 47% | 25% | |
| Three | 14% | 52% | 42% | 53% | |
| Four | 0% | 9% | 0% | 17% | |
| PH Group (%) | | | | | <0.0001 |
| One | 72% | 42% | 56% | 79% | |
| Three | 28% | 58% | 44% | 21% | |
| Initial PH therapy (%) | | | | | <0.0001 |
| None | 29% | 21% | 17% | 6% | |
| Monotherapy | 46% | 44% | 36% | 28% | |
| Dual therapy | 22% | 27% | 33% | 30% | |
| Combination w/ prostanoid | 3% | 9% | 14% | 32% | |
| Median survival (years) | Not achieved | 4.3 | 3.6 | 2.4 | <0.0001 |
| Median hospital-free survival (years) | Not achieved | 3.1 | 2.2 | 2.1 | <0.0001 |

Abbreviations: 6MWD, 6-minute walk distance; ACA, anti-centromere; BNP, B-type natriuretic peptide; CO, cardiac output; CT, computed tomography; Echo, echocardiogram; LVEF, left ventricular ejection fraction; mPAP, mean pulmonary artery pressure; PAWP, pulmonary artery wedge pressure; PH, pulmonary hypertension; ppDLCO, percent predicted diffusion capacity; ppFVC, percent predicted forced vital capacity; PVR, pulmonary vascular resistance; RVSP, right ventricular systolic pressure; SSc, systemic sclerosis.

Data are shown as mean ± standard deviation, median (interquartile range), or percentages

**Supplemental Table 3.** Baseline characteristics and outcomes for patients within each cluster generated from the 4-cluster + ILD metrics approach using the PHAROS derivation cohort.

| **Variable** | **Cluster 1** | **Cluster 2** | **Cluster 3** | **Cluster 4** | **p value** |
| --- | --- | --- | --- | --- | --- |
| | n=96 | n=88 | n=38 | n=63 | |
| Age (years) | 62 ± 9 | 53 ± 11 | 57 ± 11 | 60 ± 10 | <0.0001 |
| Sex (% female) | 94% | 100% | 0% | 92% | <0.0001 |
| Race (%) | | | | | 0.003 |
| Non-Hispanic White | 82% | 57% | 84% | 79% | |
| Non-Hispanic Black | 11% | 28% | 14% | 10% | |
| SSc subtype (%) | | | | | <0.0001 |
| Limited | 82% | 34% | 47% | 83% | |
| Diffuse | 18% | 53% | 47% | 13% | |
| Unclassified | 0% | 13% | 5% | 5% | |
| Autoantibody (%) | | | | | |
| ACA | 39% | 12% | 8% | 52% | <0.0001 |
| Anti-Scl70 | 9% | 19% | 22% | 5% | 0.01 |
| Isolated nucleolar | 22% | 21% | 31% | 22% | 0.7 |
| SSc duration (years) | 11 (6, 18) | 5 (2, 10) | 5 (2, 10) | 8 (3, 19) | 0.0001 |
| Digital ulcers (%) | 9% | 11% | 16% | 20% | 0.19 |
| ppFVC (%) | 88 (76, 98) | 65 (48, 77) | 67 (58, 75) | 79 (71, 89) | 0.0001 |
| ppDLCO (%) | 51 (41, 60) | 29 (23, 36) | 34 (28, 44) | 35 (28, 40) | 0.0001 |
| FVC/DLCO ratio | 1.8 (1.4, 2.2) | 2.2 (1.7, 2.7) | 1.8 (1.4, 2.2) | 2.3 (1.9, 2.8) | 0.0001 |
| 6MWD (m) | 400 (320, 453) | 374 (288, 433) | 383 (311, 497) | 250 (144, 338) | 0.0001 |
| Oxygen need (%) | 27% | 52% | 66% | 64% | <0.0001 |
| CT fibrosis extent (%) | | | | | <0.0001 |
| None | 50% | 16% | 7% | 66% | |
| Mild | 36% | 14% | 36% | 20% | |
| Moderate | 12% | 56% | 33% | 9% | |
| Severe | 2% | 14% | 23% | 5% | |
| Echo estimated RVSP (mmHg) | 44 (39, 53) | 49 (40, 60) | 52 (40, 65) | 77 (65, 89) | 0.0002 |
| Echo LVEF (%) | 52 (58, 65) | 60 (55, 65) | 60 (60, 62) | 60 (55, 65) | 0.36 |
| Echo pericardial effusion (%) | 24% | 21% | 32% | 57% | <0.0001 |
| mPAP (mmHg) | 28 (23, 31) | 30 (26, 39) | 31 (26, 38) | 49 (43, 54) | 0.0001 |
| PAWP (mmHg) | 11 (8, 13) | 10 (8, 12) | 10 (7, 12) | 9 (6, 11) | 0.02 |
| CO (L/min) | 5.7 (4.6, 6.4) | 5.1 (4.5, 6.0) | 5.7 (4.7, 6.3) | 3.8 (2.8, 4.5) | 0.0001 |
| PVR (Wood units) | 3.0 (2.4, 4.1) | 4.0 (3.0, 5.5) | 3.9 (2.7, 5.8) | 11.1 (8.2, 13.6) | 0.0001 |

| | | | | | |
|---|---|---|---|---|---|
| NT-proBNP or BNP category (%) | | | | | <0.0001 |
| Low | 52% | 51% | 38% | 13% | |
| Intermediate | 45% | 36% | 50% | 43% | |
| High | 3% | 13% | 13% | 45% | |
| Functional class (%) | | | | | <0.0001 |
| One | 35% | 7% | 5% | 3% | |
| Two | 49% | 38% | 34% | 37% | |
| Three | 16% | 50% | 47% | 49% | |
| Four | 0% | 6% | 13% | 11% | |
| PH Group (%) | | | | | <0.0001 |
| One | 85% | 30% | 29% | 83% | |
| Three | 15% | 70% | 71% | 17% | |
| Initial PH therapy (%) | | | | | <0.0001 |
| None | 29% | 23% | 13% | 10% | |
| Monotherapy | 44% | 49% | 47% | 25% | |
| Dual therapy | 23% | 23% | 34% | 32% | |
| Combo w/ prostanoid | 4% | 6% | 5% | 33% | |
| Median survival (years) | Not achieved | 5.2 | 4 | 3.6 | |
| Median hospital-free survival (years) | Not achieved | 3.4 | 2.3 | 2.1 | |

Abbreviations: 6MWD, 6-minute walk distance; ACA, anti-centromere; BNP, B-type natriuretic peptide; CO, cardiac output; CT, computed tomography; Echo, echocardiogram; LVEF, left ventricular ejection fraction; mPAP, mean pulmonary artery pressure; PAWP, pulmonary artery wedge pressure; PH, pulmonary hypertension; ppDLCO, percent predicted diffusion capacity; ppFVC, percent predicted forced vital capacity; PVR, pulmonary vascular resistance; RVSP, right ventricular systolic pressure; SSc, systemic sclerosis.

Data are shown as mean ± standard deviation, median (interquartile range), or percentages

**Supplemental Table 4.** Baseline characteristics and outcomes for patients with the traditional group 1 and group 3 pulmonary hypertension classification in the JHU validation cohort.

| Variable | Group 1 PH | Group 3 PH | p value |
| --- | --- | --- | --- |
| | n=79 | n=100 | |
| Age (years) | 63 ± 10 | 58 ± 11 | 0.008 |
| Sex (% female) | 77% | 71% | 0.4 |
| Race (%) | | | 0.007 |
| Non-Hispanic White | 73% | 52% | |
| Non-Hispanic Black | 24% | 38% | |
| SSc subtype (%) | | | 1 |
| Limited | 65% | 65% | |
| Diffuse | 35% | 35% | |
| Unclassified | 0% | 0% | |
| Autoantibody (%) | | | |
| ACA | 24% | 6% | 0.002 |
| Anti-Scl70 | 14% | 33% | 0.01 |
| Isolated nucleolar | 34% | 20% | 0.04 |
| SSc duration (years) | 9<br>(5, 16) | 10<br>(4.5, 16.5) | 0.89 |
| Digital ulcers (%) | 29% | 34% | 0.52 |
| ppFVC (%) | 81 ± 14 | 53 ± 16 | N/A |
| ppDLCO (%) | 50 ± 19 | 34 ± 17 | $<0.0001$ |
| FVC/DLCO ratio | 1.83 ± 0.79 | 2.00 ± 0.92 | 0.24 |
| 6MWD (m) | 357<br>(259, 430) | 309.5<br>(219, 386.5) | 0.22 |
| Oxygen need (%) | 25% | 48% | 0.003 |
| CT fibrosis extent (%) | | | N/A |
| Limited | 56% | 19% | |
| Indeterminate | 44% | 30% | |
| Extensive | 0% | 51% | |
| Echo estimated RVSP (mmHg) | 49<br>(40, 70) | 57<br>(45, 73) | 0.05 |
| Echo LVEF (%) | 60<br>(55, 65) | 60<br>(55, 62) | 0.09 |
| Echo pericardial effusion (%) | 27% | 24% | 0.21 |
| mPAP (mmHg) | 31<br>(25, 39.5) | 31<br>(25, 39.5) | 0.99 |
| PAWP (mmHg) | 9<br>(7, 10) | 8<br>(6, 10) | 0.23 |
| CO (L/min) | 4.6<br>(3.6, 5.5) | 4.5<br>(3.6, 5.3) | 0.34 |
| PVR (Wood units) | 4.5<br>(3.1, 7.1) | 4.8<br>(3.4, 7.4) | 0.38 |
| NT-proBNP (pg/mL) | 343<br>(171, 1465) | 414<br>(139, 1505) | 0.88 |
| NT-proBNP or BNP category (%) | | | 0.91 |
| Low | 48% | 45% | |

| | | | |
|---|---|---|---|
| Intermediate | 22% | 23% | |
| High | 30% | 32% | |
| Functional class (%) | | | 0.12 |
| One | 7% | 3% | |
| Two | 43% | 36% | |
| Three | 47% | 61% | |
| Four | 3% | 0% | |
| PH Group (%) | | | N/A |
| One | 100% | 0% | |
| Three | 0% | 100% | |
| PH therapy (%) | | | <0.0001 |
| None | 14% | 18% | |
| Monotherapy | 27% | 50% | |
| Dual therapy | 43% | 14% | |
| Combo w/ prostanoid | 16% | 18% | |
| Median transplant-free survival (years) | 6.1 | 3.6 | 0.003 |
| Median hospital and transplant-free survival (years) | 3.6 | 1.4 | <0.0001 |

Abbreviations: 6MWD, 6-minute walk distance; ACA, anti-centromere; BNP, B-type natriuretic peptide; CO, cardiac output; CT, computed tomography; Echo, echocardiogram; LVEF, left ventricular ejection fraction; mPAP, mean pulmonary artery pressure; PAWP, pulmonary artery wedge pressure; PH, pulmonary hypertension; ppDLCO, percent predicted diffusion capacity; ppFVC, percent predicted forced vital capacity; PVR, pulmonary vascular resistance; RVSP, right ventricular systolic pressure; SSc, systemic sclerosis.

Data are shown as mean ± standard deviation, median (interquartile range), or percentages

**Supplemental Table 5.** Variable weights from the 4-cluster approach derived from the PHAROS cohort and then used via the weighted Gowers clustering approach to assign individual patients from the validation cohort to representative clusters.

| Variable | Type | F-statistic[a] | Raw weight | Normalized weight (sum = 10) |
|---|---|---|---|---|
| Digital ulcers | Binary | 4100 | 0.917 | 9.17 |
| PVR | Continuous | 97 | 0.0217 | 0.217 |
| mPAP | Continuous | 90 | 0.0201 | 0.201 |
| Echo RVSP | Continuous | 55 | 0.0123 | 0.123 |
| Cutaneous subtype | Categorical | 32 | 0.00716 | 0.0716 |
| Age | Continuous | 25 | 0.00559 | 0.0559 |
| Functional class | Ordinal | 20 | 0.00447 | 0.0447 |
| Sex | Binary | 18 | 0.00403 | 0.0403 |
| SSc duration | Continuous | 17 | 0.0038 | 0.038 |
| 6MWD | Continuous | 16 | 0.00358 | 0.0358 |
| **Total** | | 4470 | 1 | 10 |

Abbreviations: 6MWD, 6-minute walk distance; Echo, echocardiogram; mPAP, mean pulmonary artery pressure; PVR, pulmonary vascular resistance; RVSP, right ventricular systolic pressure; SSc, systemic sclerosis.

[a]The F-statistic was used to derive a normalized weight (see Supplemental Methods for further details).

**Supplemental Table 6.** Mean values for cluster-defining variables between the PHAROS derivation cohort and the JHU validation cohort. Relative differences <20% indicate successful cluster generalization.

| Variable | Derivation mean | Validation mean | Absolute Difference | Relative Difference |
| --- | --- | --- | --- | --- |
| *Cluster 1* | | | | |
| Digital ulcers | 0% | 0% | 0% | 0% |
| PVR | 3.63 | 4.15 | 0.51 | 14.1% |
| mPAP | 29.1 | 27.4 | -1.7 | 5.9% |
| Echo RVSP | 45.9 | 50.5 | 4.5 | 9.9% |
| % Limited subtype | 88% | 92% | 4% | 5.0% |
| Age | 62.2 | 62.9 | 0.7 | 1.1% |
| Functional class | 2.0 | 2.3 | 0.3 | 12.9% |
| % Female | 100% | 73% | -27% | 27.0% |
| 6MWD | 387.2 | 358.1 | -29.2 | 7.5% |
| SSc duration | 13 | 10.1 | -2.8 | 21.9% |
| *Cluster 2* | | | | |
| Digital ulcers | 0% | 0% | 0% | 0% |
| PVR | 4.19 | 5.10 | 0.91 | 21.7% |
| mPAP | 31.4 | 31.9 | 0.5 | 1.6% |
| Echo RVSP | 51.2 | 54.6 | 3.5 | 6.8% |
| % Limited subtype | 27% | 4% | -23% | 85.0% |
| Age | 51.3 | 57.4 | 6.0 | 11.8% |
| Functional class | 3.0 | 2.7 | -0.3 | 9.3% |
| % Female | 64% | 69% | 5% | 7.8% |
| 6MWD | 376.0 | 276.4 | -100.0 | 26.5% |
| SSc duration | 5.5 | 8.3 | 2.9 | 53.2% |
| *Cluster 3* | | | | |
| Digital ulcers | 100% | 100% | 0% | 0% |
| PVR | 6.76 | 5.37 | -1.39 | 20.6% |
| mPAP | 38.0 | 32.4 | -5.6 | 14.7% |
| Echo RVSP | 60.5 | 53.3 | -7.2 | 11.9% |
| % Limited subtype | 63% | 54% | -9% | 14.3% |
| Age | 56.7 | 57.6 | 0.9 | 1.6% |
| Functional class | 2.0 | 2.6 | 0.6 | 29.6% |
| % Female | 76% | 77% | 1% | 1.3% |
| 6MWD | 328.7 | 328.5 | -0.2 | 0.1% |
| SSc duration | 12.8 | 15.1 | 2.3 | 18.3% |
| *Cluster 4* | | | | |
| Digital ulcers | 0% | 0% | 0% | 0% |
| PVR | 11.59 | 11.24 | -0.35 | 3.0% |
| mPAP | 48.3 | 47.3 | -1.0 | 2.1% |
| Echo RVSP | 77.2 | 78.1 | 0.9 | 1.2% |
| % Limited subtype | 76% | 78% | 2% | 2.6% |
| Age | 62.4 | 62.4 | 0 | 0% |
| Functional class | 3.0 | 2.8 | -0.2 | 7.3% |
| % Female | 83% | 72% | -12% | 13.2% |
| 6MWD | 247.1 | 274.7 | 27.6 | 11.2% |
| SSc duration | 8.8 | 9.9 | 1.2 | 13.2% |

Abbreviations: 6MWD, 6-minute walk distance; Echo, echocardiogram; mPAP, mean pulmonary artery pressure; PVR, pulmonary vascular resistance; RVSP, right ventricular systolic pressure; SSc, systemic sclerosis.

### Supplemental Figure Legends

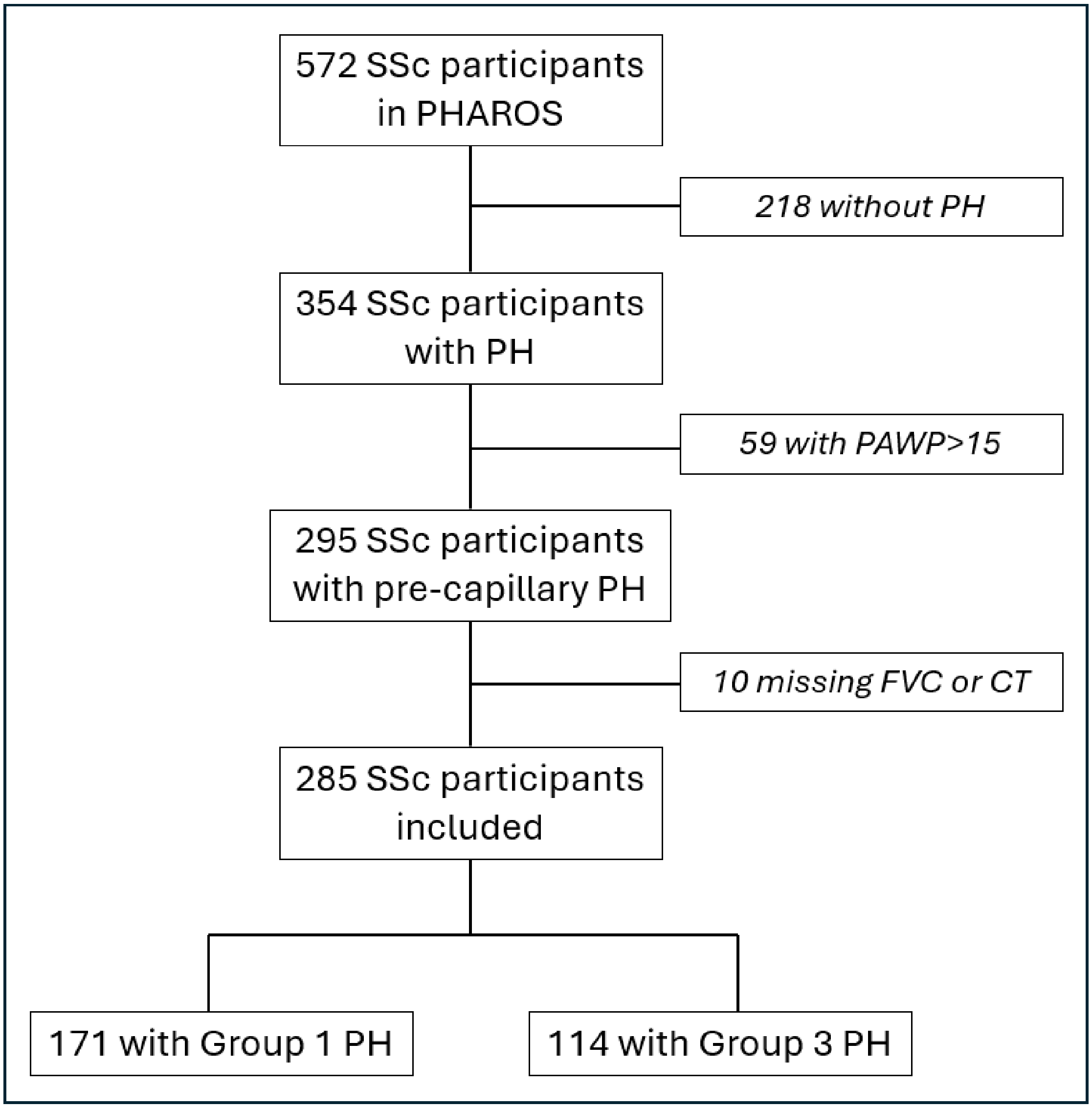


**Supplemental Figure 1** Selection criteria and patient exclusion from the PHAROS derivation cohort. CT, computed tomography; FVC, forced vital capacity; PAWP, pulmonary artery wedge pressure; PH, pulmonary hypertension; SSc, systemic sclerosis.

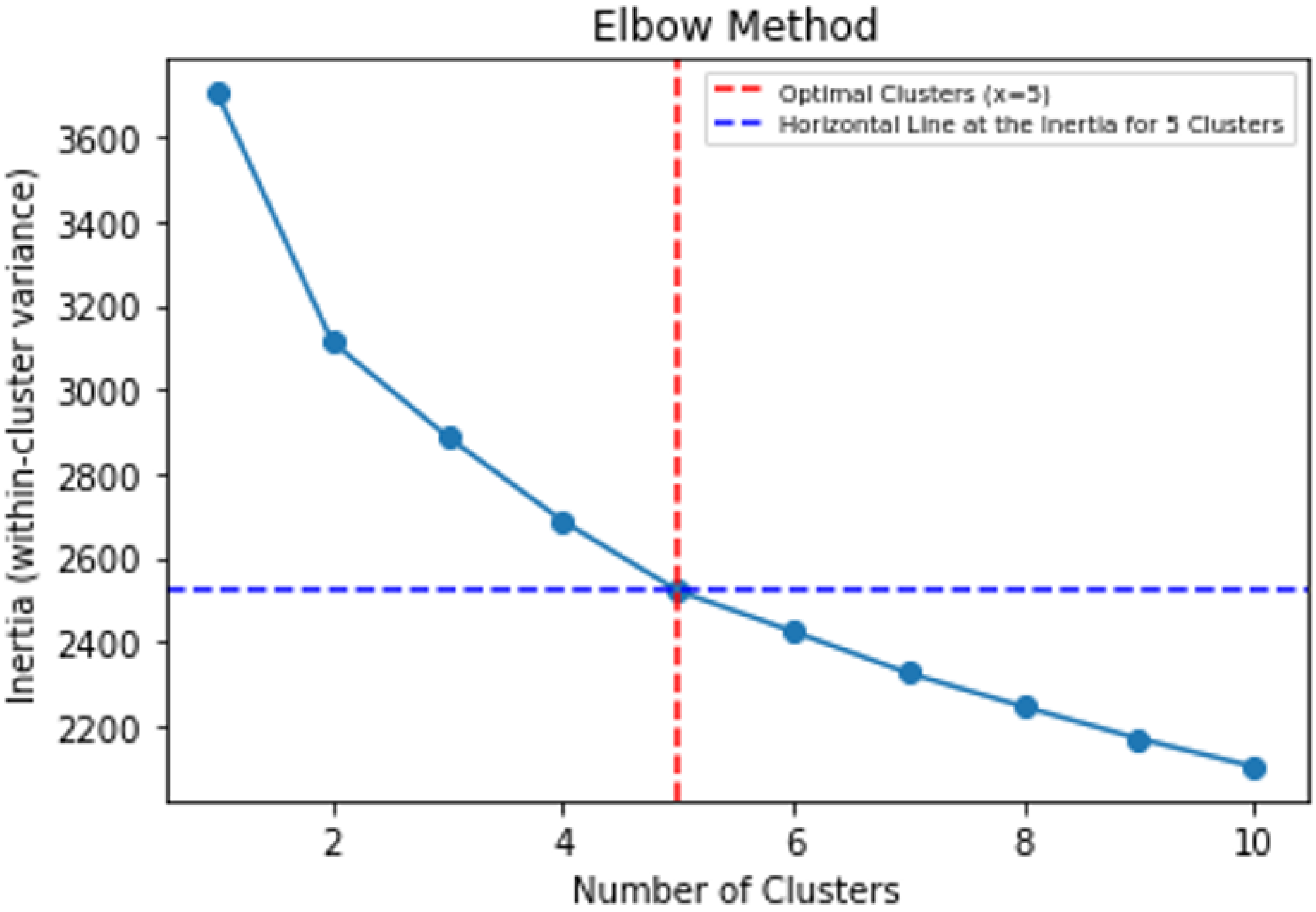


**Supplemental Figure 2.** Elbow method for determining the optimal initial number of clusters for K-means clustering. The within-cluster variance is shown on the y-axis.

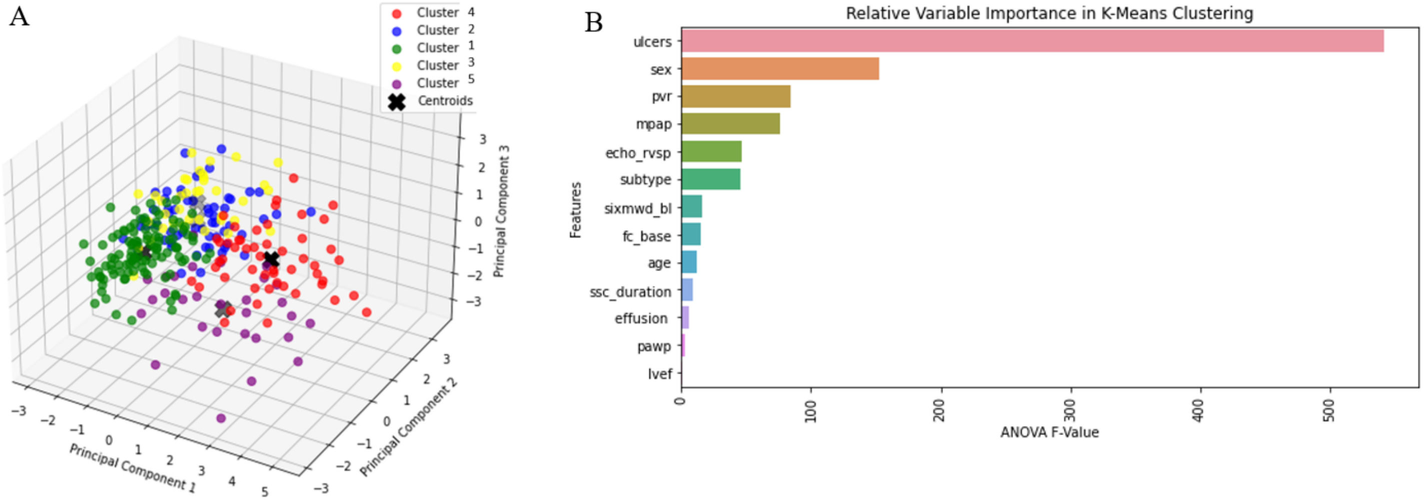


**Supplemental Figure 3.** (A) 3-dimensional principal component analysis plot demonstrating the five distinct clusters identified with K-means clustering. The black “x” marks the centroid for each of the clusters. (B) Relative variable importance plot for the 5-cluster approach showing the relative weights in descending order from top to bottom. PVR, pulmonary vascular resistance; mPAP, mean pulmonary artery pressure; Echo RVSP, echocardiogram-estimated right ventricular systolic pressure; SSc, systemic sclerosis; 6MWD, 6-minute walk distance; PAWP, pulmonary artery wedge pressure; LVEF, left ventricular ejection fraction.

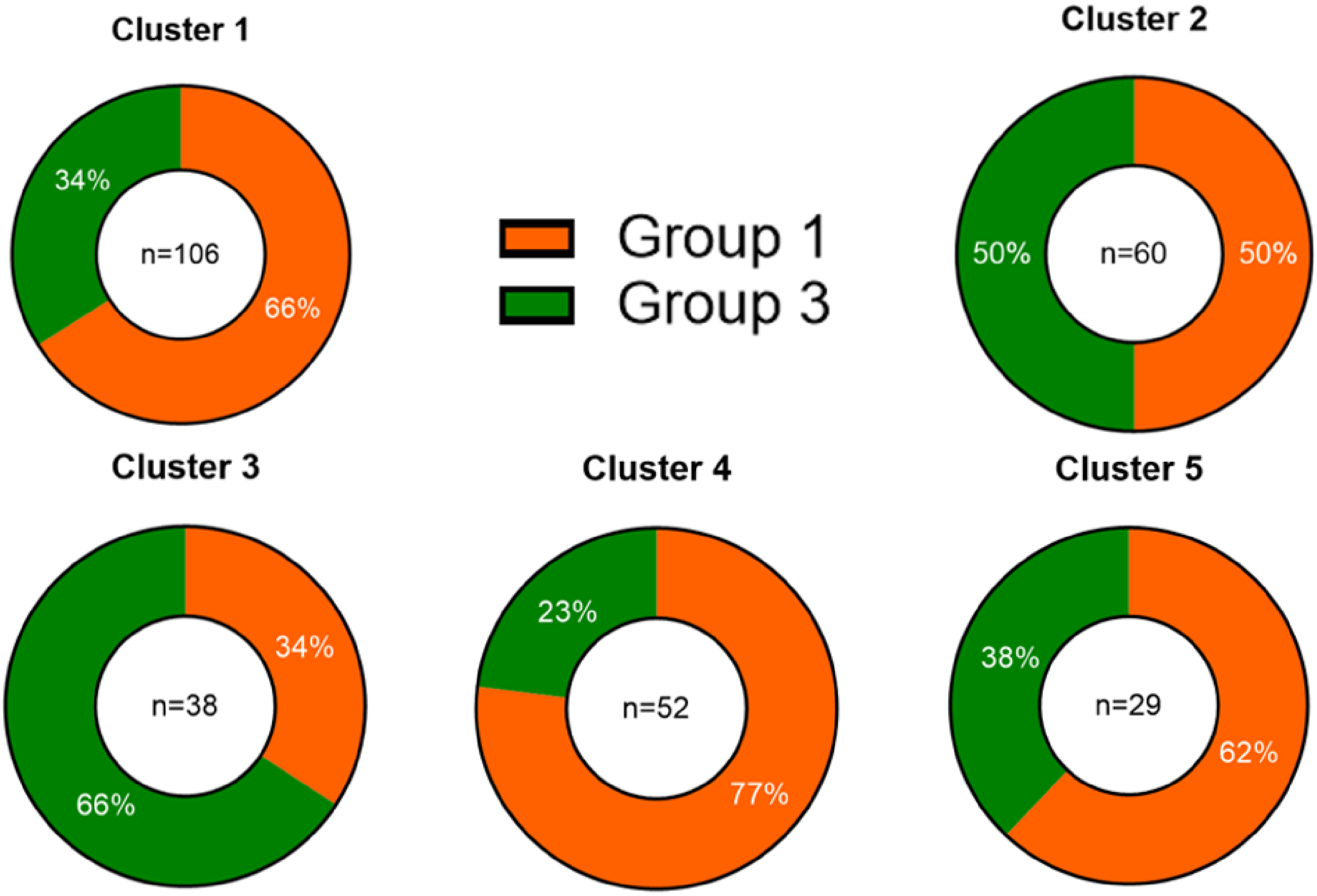


**Supplemental Figure 4.** Proportion of patients with traditionally defined groups 1 and 3 pulmonary hypertension within each of the 5 clusters.

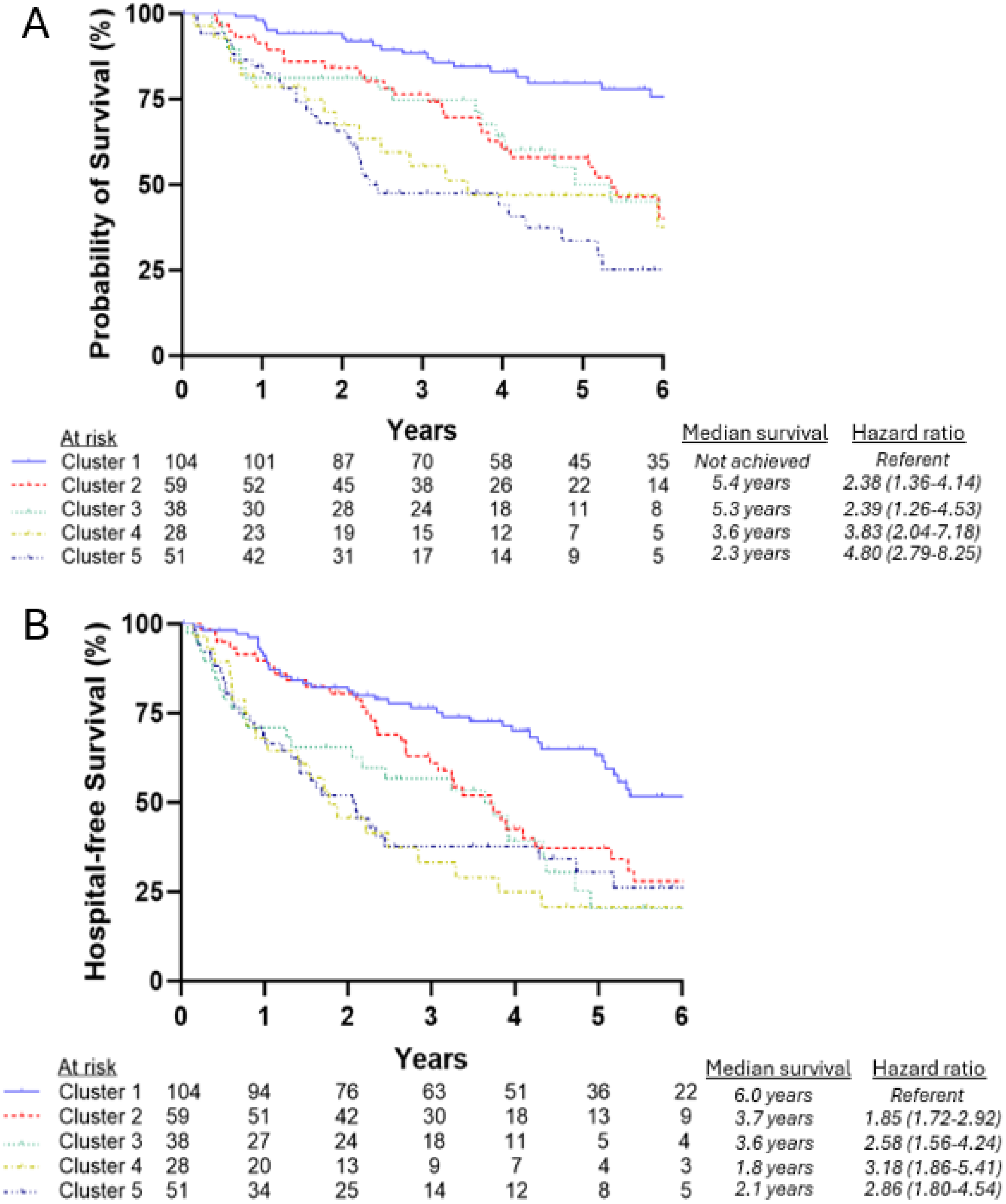


| At risk | | | | | | | | Median survival | Hazard ratio |
| --- | --- | --- | --- | --- | --- | --- | --- | --- | --- |
| Cluster 1 | 104 | 101 | 87 | 70 | 58 | 45 | 35 | *Not achieved* | *Referent* |
| Cluster 2 | 59 | 52 | 45 | 38 | 26 | 22 | 14 | *5.4 years* | *2.38 (1.36-4.14)* |
| Cluster 3 | 38 | 30 | 28 | 24 | 18 | 11 | 8 | *5.3 years* | *2.39 (1.26-4.53)* |
| Cluster 4 | 28 | 23 | 19 | 15 | 12 | 7 | 5 | *3.6 years* | *3.83 (2.04-7.18)* |
| Cluster 5 | 51 | 42 | 31 | 17 | 14 | 9 | 5 | *2.3 years* | *4.80 (2.79-8.25)* |

| At risk | | | | | | | | Median survival | Hazard ratio |
| --- | --- | --- | --- | --- | --- | --- | --- | --- | --- |
| Cluster 1 | 104 | 94 | 76 | 63 | 51 | 36 | 22 | *6.0 years* | *Referent* |
| Cluster 2 | 59 | 51 | 42 | 30 | 18 | 13 | 9 | *3.7 years* | *1.85 (1.72-2.92)* |
| Cluster 3 | 38 | 27 | 24 | 18 | 11 | 5 | 4 | *3.6 years* | *2.58 (1.56-4.24)* |
| Cluster 4 | 28 | 20 | 13 | 9 | 7 | 4 | 3 | *1.8 years* | *3.18 (1.86-5.41)* |
| Cluster 5 | 51 | 34 | 25 | 14 | 12 | 8 | 5 | *2.1 years* | *2.86 (1.80-4.54)* |

**Supplemental Figure 5.** Overall survival (A) and hospitalization-free survival (B) for patients in each of the 5 clusters from the PHAROS derivation cohort.

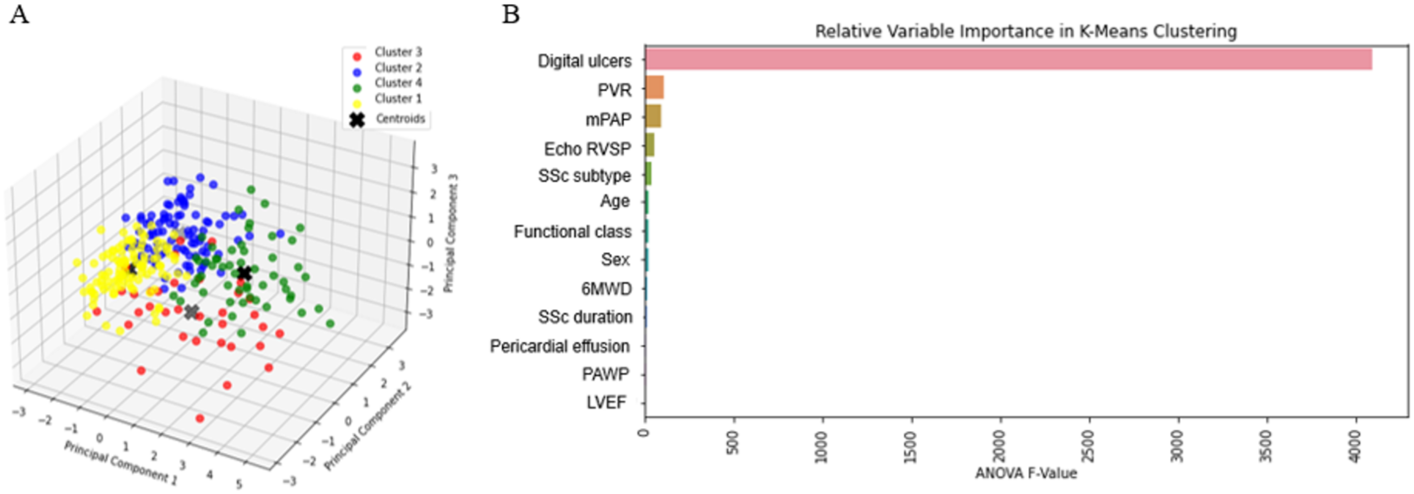


**Supplemental Figure 6.** (A) Three-dimensional principal component analysis plot demonstrating the four distinct clusters identified by K-means clustering. The black “x” marks the centroid for each of the clusters. (B) Relative variable importance plot for the 4-cluster approach showing the relative weights in descending order from top to bottom. PVR, pulmonary vascular resistance; mPAP, mean pulmonary artery pressure; Echo RVSP, echocardiogram-estimated right ventricular systolic pressure; SSc, systemic sclerosis; 6MWD, 6-minute walk distance; PAWP, pulmonary artery wedge pressure; LVEF, left ventricular ejection fraction.

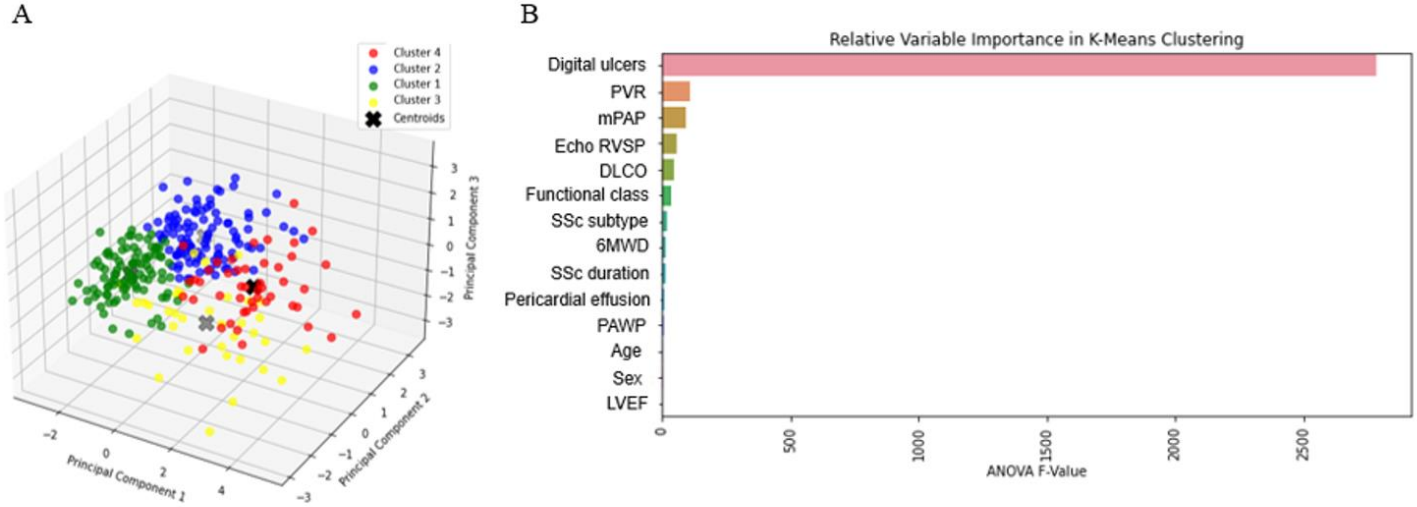


**Supplemental Figure 7.** (A) Three-dimensional principal component analysis plot demonstrating the four distinct clusters identified by K-means clustering when DLCO was incorporated as a clustering variable. The black “x” marks the centroid for each of the clusters. (B) Relative variable importance plot for the 4-cluster + DLCO approach, showing the relative weights in descending order from top to bottom. PVR, pulmonary vascular resistance; mPAP, mean pulmonary artery pressure; Echo RVSP, echocardiogram-estimated right ventricular systolic pressure; DLCO, diffusion capacity for carbon monoxide; SSc, systemic sclerosis; 6MWD, 6-minute walk distance; PAWP, pulmonary artery wedge pressure; LVEF, left ventricular ejection fraction.

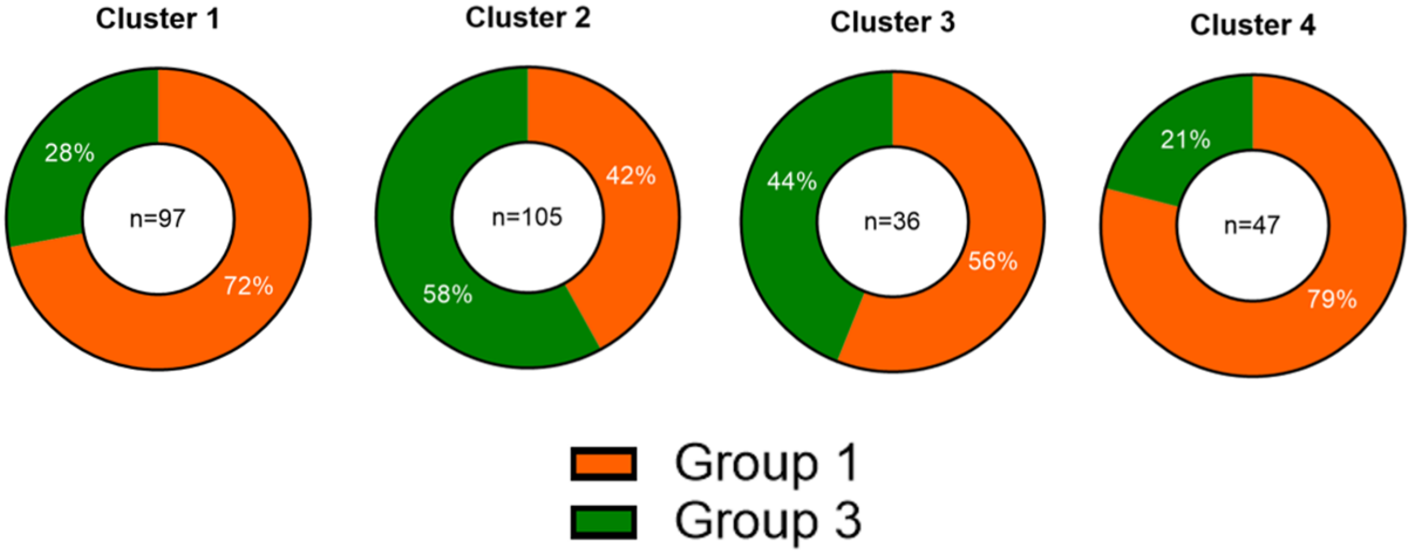


**Supplemental Figure 8.** Proportion of patients with traditionally defined groups 1 and 3 pulmonary hypertension within each of the 4 clusters when DLCO was incorporated as a clustering variable.

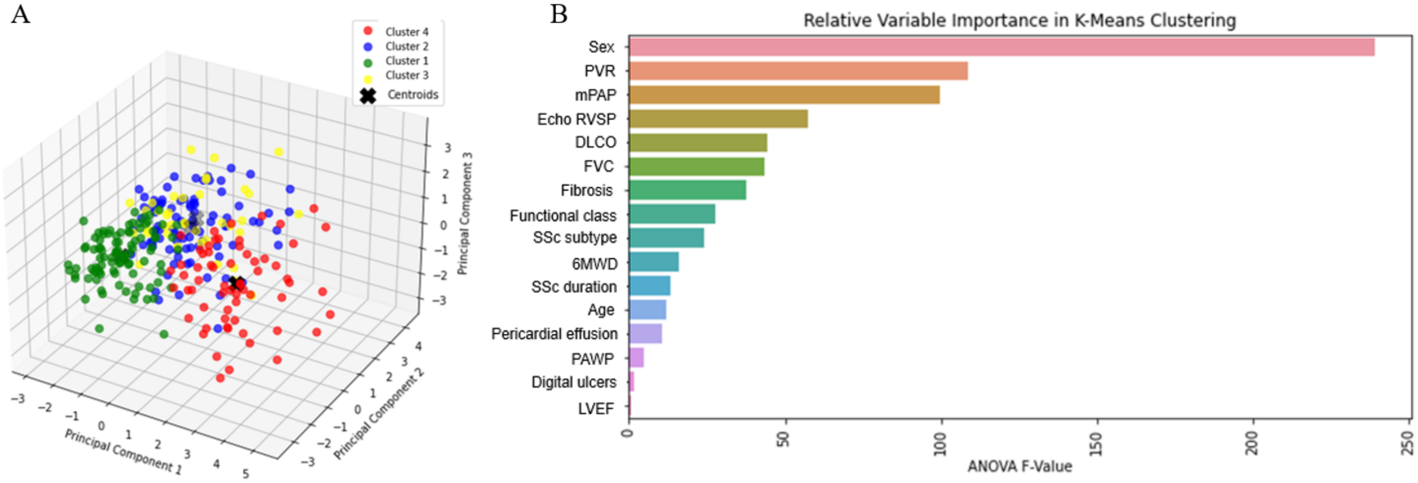


**Supplemental Figure 9.** (A) Three-dimensional principal component analysis plot demonstrating the four distinct clusters identified by K-means clustering when ILD metrics were incorporated as clustering variables. The black “x” marks the centroid for each of the clusters. (B) Relative variable importance plot for the 4-cluster + ILD metrics approach, showing the relative weights in descending order from top to bottom. ILD, interstitial lung disease; PVR, pulmonary vascular resistance; mPAP, mean pulmonary artery pressure; Echo RVSP, echocardiogram-estimated right ventricular systolic pressure; DLCO, diffusion capacity for carbon monoxide; SSc, systemic sclerosis; 6MWD, 6-minute walk distance; PAWP, pulmonary artery wedge pressure; LVEF, left ventricular ejection fraction.

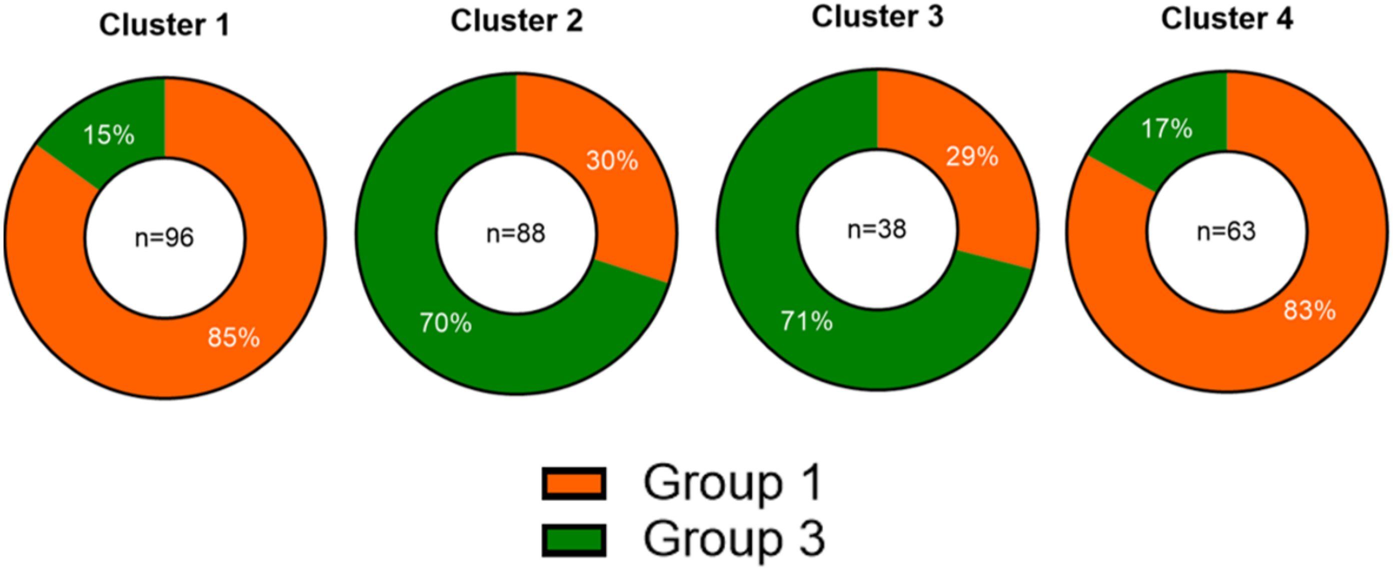


**Supplemental Figure 10.** Proportion of patients with traditionally defined groups 1 and 3 pulmonary hypertension within each of the 4 clusters when ILD metrics were incorporated as clustering variables.

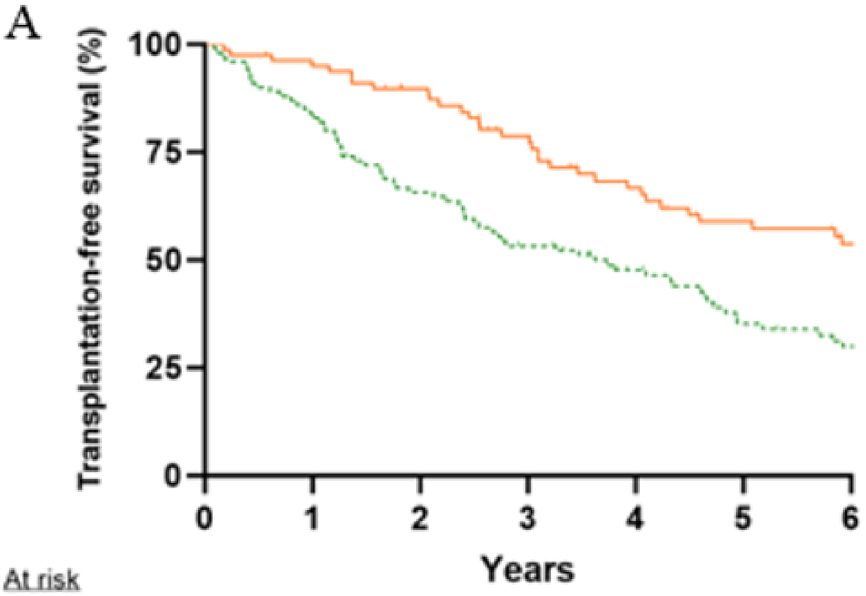


| At risk | 0 | 1 | 2 | 3 | 4 | 5 | 6 | Median survival | Hazard ratio |
|---|---|---|---|---|---|---|---|---|---|
| Group 1 PH | 79 | 75 | 68 | 55 | 44 | 37 | 32 | *6.1 years* | *Referent* |
| Group 3 PH | 100 | 85 | 65 | 51 | 40 | 29 | 24 | *3.6 years* | *1.72 (1.20-2.49)* |

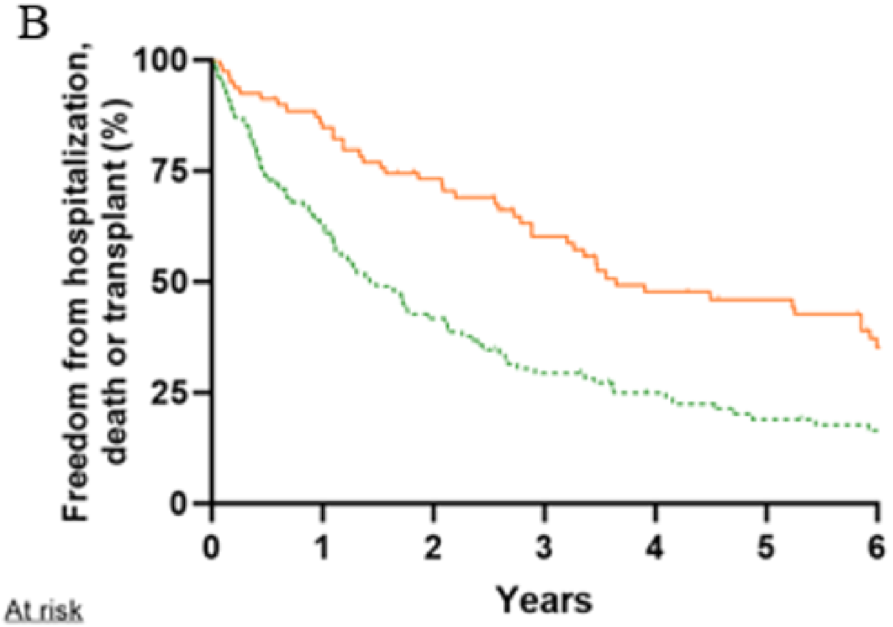


| At risk | 0 | 1 | 2 | 3 | 4 | 5 | 6 | Median survival | Hazard ratio |
|---|---|---|---|---|---|---|---|---|---|
| Group 1 PH | 79 | 67 | 55 | 41 | 31 | 28 | 20 | *3.6 years* | *Referent* |
| Group 3 PH | 100 | 64 | 42 | 29 | 22 | 17 | 14 | *1.4 years* | *1.99 (1.42-2.79)* |

**Supplemental Figure 11.** Overall survival (A) and hospitalization-free survival (B) for patients with traditionally defined group 1 and group 3 pulmonary hypertension from the JHU validation cohort.

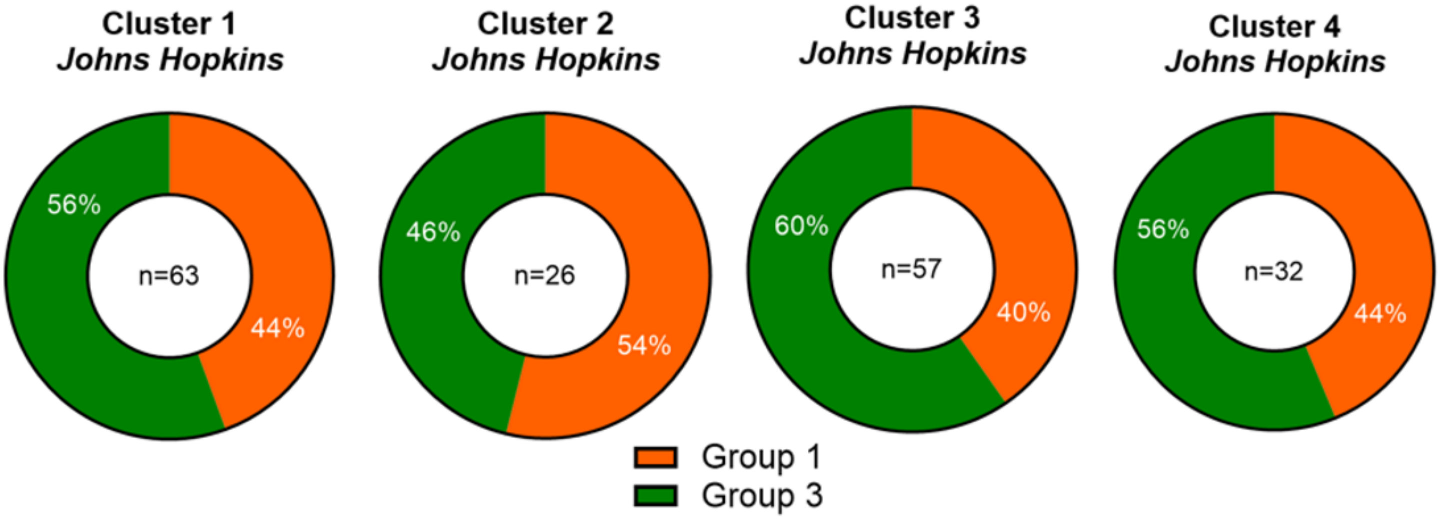


**Supplemental Figure 12.** Proportion of patients with traditionally defined groups 1 and 3 pulmonary hypertension within each of the 4 clusters when the 4-cluster approach was applied to the JHU validation cohort.

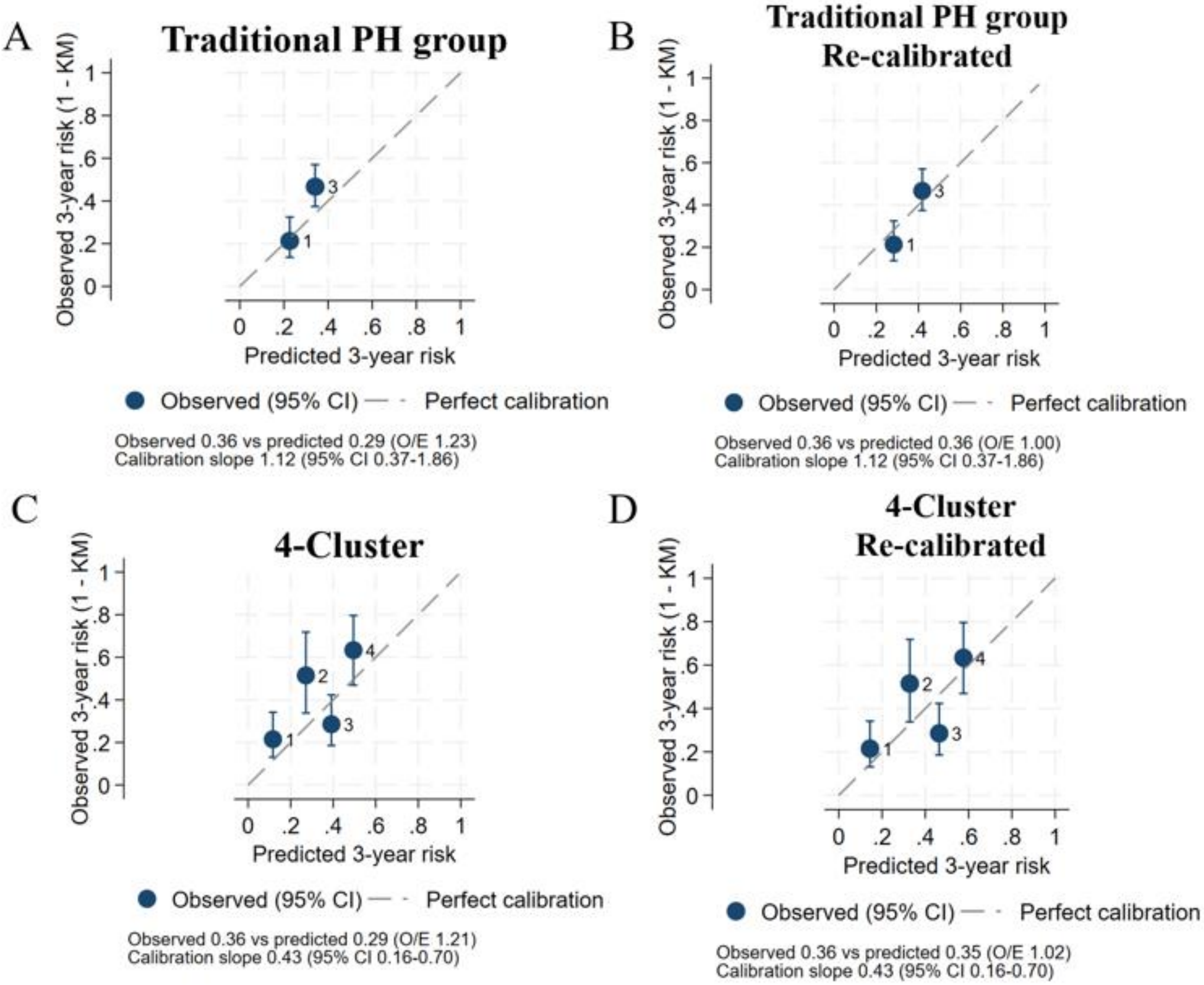


**Supplemental Figure 13.** Calibration curves for predicted 3-year risk of death or transplant in the JHU validation cohort. Predicted risk was derived from models developed in PHAROS for (A) traditional PH group classification, (B) traditional PH group classification after recalibration of the baseline hazard to the validation cohort, (C) the 4-cluster model, and (D) the 4-cluster model after baseline recalibration. Points show observed 3-year risk (1 − Kaplan-Meier estimate) with 95% confidence intervals for each PH group or cluster (numeric labels), plotted against mean predicted risk. The dashed line of identity indicates perfect calibration; points above the line indicate underestimation and points below the line overestimation of risk. O/E is the ratio of observed to expected (predicted) risk, with values >1 indicating underestimation. The calibration slope is the coefficient of the PHAROS-derived linear predictor in the validation cohort; 1 indicates that relative risks between groups are reproduced.
